# Addressing Gendered Barriers to Immunization Uptake among Zero-Dose Children in Haruka Woreda, Afar Region, Ethiopia

**DOI:** 10.64898/2026.12.22.26371113

**Authors:** Dejene Duguma, Finina Abebe Ware, Andamlak Asfaw, Habtamu Belete, Tahir Mohammed, Nigussie Terefe, Rahel Belete, Kedir Bezabih, Tesfaye Amare, Justin C Graves, Jillian Hirano, Awole Gudale, Abdo Oumer, Mohammed Humed, Melkamu Ayalew, Yohannes Lakew, Mesfin Kasaye, Tosin Ogunsipe, Jenny Sequeira, Nancy Fullman, Yesunesh Teshome

## Abstract

**Background:** Zero-dose (ZD) children remain concentrated in settings of compounded disadvantages. Ethiopia has improved national immunization performance, yet substantial disparities persist across regions and population settings, with pastoralist regions such as Afar reporting the country’s lowest coverage and high ZD rates.

**Program Design and Implementation:** We applied a learn-by-doing (LxD) approach combining human-centred design (HCD), continuous learning, and an embedded gender lens in Haruka Woreda, Afar Region, Ethiopia, across three phases: 1) diagnosis, 2) intervention co-creation, and 3) implementation. Diagnosis involved triangulating quantitative data from ZD caregivers with qualitative data collected from ZD caregivers, health workers, managers, and community and religious leaders, as well as conducting HCD exercises like journey mapping and participatory root cause analyses. Diagnosis findings informed co-creation and prototyping with end users, followed by implementation with continuous learning. A gender lens was applied throughout the phases, with findings organized using the UNICEF Global Gender Analysis Tool.

**Outcomes:** The diagnosis phase revealed that fear of post-vaccination side effects was not simply a knowledge gap but a gender-related household issue: ZD mothers often managed side effects alone and experienced blame, while fathers, who largely influenced vaccination decisions, lacked knowledge about vaccine side effects and their management. In response, a co-created intervention, Community Connect for AEFI Response, was developed, consisting of three gender-matched caregiver group sessions on vaccination benefits and schedules, management of common side effects, and male engagement and shared decision-making. From July 2025 to December 2025, 111 mothers and 103 fathers participated in the intervention, with parents reporting improved knowledge, reduced household blame and conflict, and greater male involvement in vaccination and childcare. Continuous learning identified social criticism faced by some fathers for taking on supportive caregiving roles; in response, implementers engaged with religious leaders, who reinforced shared caregiving as consistent with religious and family responsibilities during sermons. Over the six months of implementation, 180 previously ZD children had received Penta1 through facilities and outreach sites associated with the intervention.

**Conclusions:** Applying a gender lens throughout diagnosis, Co-creation, implementation, and adaptation revealed individual, household and community level gendered drivers that could be overlooked when ZD challenges are framed primarily as knowledge or service-access problems. Gender-responsive programming benefits from continuous learning to identify and respond to new unintended consequences that may emerge as gender norms are challenged.

**Teaser Key Message:** Applying a learn-by-doing approach enabled to identify key gender-related barriers to vaccination, including inequities in household decision-making, access to information, and post-vaccination care, which informed the design of a community-led intervention in Afar, Ethiopia.

**Key Findings:**

- Root cause analyses with an explicit gender lens changed the understanding of a prioritized driver of zero-dose: fear of post-vaccination side effects was not only a knowledge or risk-perception issue but was shaped by gendered barriers such as unequal caregiving responsibilities, household decision-making, and blame.
- Community-led, gender-matched caregiver discussions created a safe, practical platform for improving knowledge, strengthening male engagement, and addressing household dynamics around vaccination and post-vaccination care.
- Promoting gender-responsive change can result in unintended consequences, as experienced by men facing new social pressures when they became more involved in caregiving; nonetheless, continuous learning practices helped to swiftly identify and address those consequences in a culturally responsive manner

**Key Implications:**

- **Program managers**: Integrate gender analysis into routine immunization strategies to identify gendered barriers that conventional situational assessments may miss, and monitor unintended consequences as interventions are implemented and adapted.
- **Policy makers:** Strengthen collaboration between community structures and the health system to support identification and linkage of zero-dose families, while treating gender responsiveness as an ongoing practice within routine immunization programming rather than as a standalone intervention component.

## Background

Immunization stands as one of history’s greatest public health achievements, preventing millions of deaths and disabilities annually,^1–6^ yet an estimated 13.5 million children worldwide remain zero-dose (ZD),^7^ as defined as never having received a first dose of a DTP-containing vaccine within the first year of life.^7,8^ Communities with high ZD children are a marker of health system inequities and compounding vulnerabilities,^9,10^ with an estimated 50% of all ZD children living in three main contexts: conflict settings, rural remote areas, and urban slums.^9,11,12^ Despite substantial progress in Ethiopia’s immunization program, with DTP1 and DTP3 coverage reaching 84% and 81%, respectively, in 2025^7^, significant subnational inequities persist across regions. In 2025, Ethiopia contributed approximately 650,000 ZD children to global ZD burden, representing 9% of Africa’s total burden.^7^ National evaluations and surveys show that low maternal education, geographic remoteness, limited access to health facilities, shortages of health workers, and service delivery constraints remain major barriers to vaccination, particularly in underserved and pastoralist communities.^11,13–16^

Afar is among Ethiopia’s lowest-performing regions for childhood immunization. According to the 2023 National Immunization Survey,^13^ DPT3 coverage in Afar was only 34% while ZD prevalence was 40%, compared with 97% and 1% in Addis Ababa, respectively. The region’s predominantly pastoralist lifestyle, dispersed settlements, and limited health infrastructure pose significant challenges to vaccine access and utilization. Evidence indicates that caregivers face difficulties related to the availability and proximity of vaccination services, convenient service schedules, and transportation costs.^14,17^ The 2021-2022 Service Provision Assessment survey found that only 40% of health facilities in Afar provided daily vaccination services, 11% of villages lacked a health facility, more than half of communities travelled over 30 minutes to reach the nearest facility, and only 63% of facilities had all basic childhood vaccines in stock on the survey day.^18^

### Gender barriers in pastoralist context

Gender-related barriers are increasingly recognized as important determinants of childhood immunization coverage and equity,^19–21^ operating across individual, household, community, and structural levels^22,23^. Across many settings, gender norms, roles, and power dynamics influence caregivers’ ability to access and utilize vaccination services. These barriers are further shaped by broader social and structural factors, including poverty, education, cultural norms, and geographic isolation.^25–27^ These challenges are particularly pronounced in pastoralist regions such as Afar, where women shoulder both household and livelihood responsibilities while often requiring their husbands’ permission or financial support to seek healthcare. In Ethiopia, evidence shows that greater maternal decision-making power is associated with higher immunization coverage and lower rates of ZD and under-immunized (UI) children.^17^ Combined with the region’s dispersed settlements, mobility patterns, and limited access to health services, these gender-related constraints significantly reduce access to and uptake of vaccination services, contributing to the persistently high burden of ZD and UI children in Afar.^17,28,29^

### Learning-by-doing (LxD) Approaches to Address Persistent Health Service Challenges

Human-centred design (HCD) is increasingly being used in global health and immunization programs to understand caregivers’ lived experiences, identify context-specific barriers, and co-design locally relevant solutions.^30–33^ Applications in countries such as South Sudan, Ethiopia, Ghana, and Nigeria have demonstrated how HCD can uncover structural, behavioural, socio-cultural, communication, and gender-related barriers that are often overlooked by conventional assessments, leading to community-driven interventions tailored to local needs.^34–37^ Despite its growing use, evidence on the full implementation cycle of HCD remains limited, with most studies focusing on problem identification and co-creation while providing less documentation on implementation, adaptation, learning, sustainability, and long-term effectiveness of co-designed interventions.^32,36,38^ This gap highlights the need for approaches that extend beyond design to support continuous learning and improvement during implementation. HCD aligns closely with adaptive management^39–41^ and quality improvement approaches which emphasize iterative cycles of action, monitoring, learning, and adaptation.^42^ Together, these approaches can strengthen immunization programs by enabling real-time problem solving, data-driven decision-making, and continuous refinement of interventions to improve coverage, equity, and reach among zero-dose and under-immunized populations.^42–44^ Bringing these approaches together through iterative learning, adaptation, and user-centred problem-solving is known as learn-by-doing (LxD) (Box 1).^45^

#### Box 1. Learn-by-Doing: where human-centred design and continuous learning connect

“Learn-by-doing (LxD) is a general term for a set of approaches that can be used to better understand and address persistent health system challenges, supporting more flexible, efficient, and equitable health service delivery.
LxD embeds human-centred design, adaptive management or continuous quality improvement, and gender-responsive practices in routine health system workflows to improve processes, products or tools, and planning at different levels of the health system. End users, such as caregivers, community members, and frontline providers, work together with health program implementers to:

- Identify actionable drivers and root causes
- Co-design interventions to ensure feasibility, relevance, and ownership
- Continuously review and adapt interventions to identify what is working, what is not, and how they can be improved”

Under the Zero-Dose Learning Agenda (ZDLA) initiative (Box 2),^47,48^ we applied LxD approaches to better understand root causes of ZD status and iteratively implement co-designed interventions based on local needs in Haruka woreda, Afar Region, Ethiopia. The program case study illustrates how iterative, gender-responsive root cause analysis informed the co-design and implementation of the Community Connect for AEFI Response Intervention. We document the full LxD implementation cycle encompassing diagnosis, co-creation, implementation and continuous learning phase to distil lessons for those strengthening immunization and primary health care in underserved settings including pastoralist areas where immunization performance typically lags.

#### Box 2: Zero-Dose Learning Agenda

The Zero-Dose Learning Agenda (ZDLA) was a 2-year learning initiative to better understand how to accelerate progress toward the IA2030 goal of achieving a 50% reduction in zero-dose (ZD) children. Through ZDLA, partners applied learn-by-doing (LxD) techniques and practices in high-ZD settings to:

- Diagnose drivers of ZD and understand their root causes
- Work collaboratively with end-users, including caregivers, community leaders, healthcare workers, and government officials, to co-design, implement, and iteratively adapt interventions
- Reflect gender-related barriers and responsiveness
- Capture costing information

ZDLA operated across select subnational areas in DRC, Ethiopia, India, Kenya, Nigeria, and Pakistan from 2023-2025.

### Program Description

#### Setting and Context

Haruka Woreda is a predominantly pastoralist woreda in Gabi Rasu Zone of Afar Region of Ethiopia, located within the Middle Awash River Basin and characterized by seasonal population mobility and dispersed settlements. Pastoralist households move periodically in search of water and grazing areas for livestock, creating unique challenges for maintaining continuity of routine health services and identifying children who have never accessed vaccination services. The woreda has two Primary Health Care Units (PHCUs), Andido and Kusra, with Andido PHCU as the facility supporting intervention implementation. Andido serves a catchment of 30,844 total population (and 830 annual under-1 children) across 6 kebeles through 1 health centre and 5 health posts. The PHCU provides routine immunization (RI) and other primary health care services through fixed and outreach approaches to communities living across a geographically dispersed catchment area. As a pastoralist setting, access to immunization services in Haruka is influenced by the interaction between mobility and health system constraints. Many communities live far from health facilities, with access further affected by limited transportation options, poor road infrastructure, and seasonal environmental challenges such as flooding that can restrict movement.^17^ The woreda also operates within a context of limited health infrastructure and reliance on outreach and community-based approaches to reach remote populations.

### Program Design and Implementation

#### Overview

ZDLA work implemented in Andido PHCU, Haruka was implemented through three interconnected phases from June 2024 to December 2025: 1) diagnosis, 2) intervention co-creation and 3) intervention implementation with continuous learning (Figure 1). All activities sought to include a wide range of stakeholders including caregivers involved in childhood immunization, and gender lens was integrated into each phase, with syntheses guided by the UNICEF Global Gender Analysis Tool.^23,49^ In combination, all activities and findings informed intervention design, implementation, and onward adaptations.

**Figure 1:**
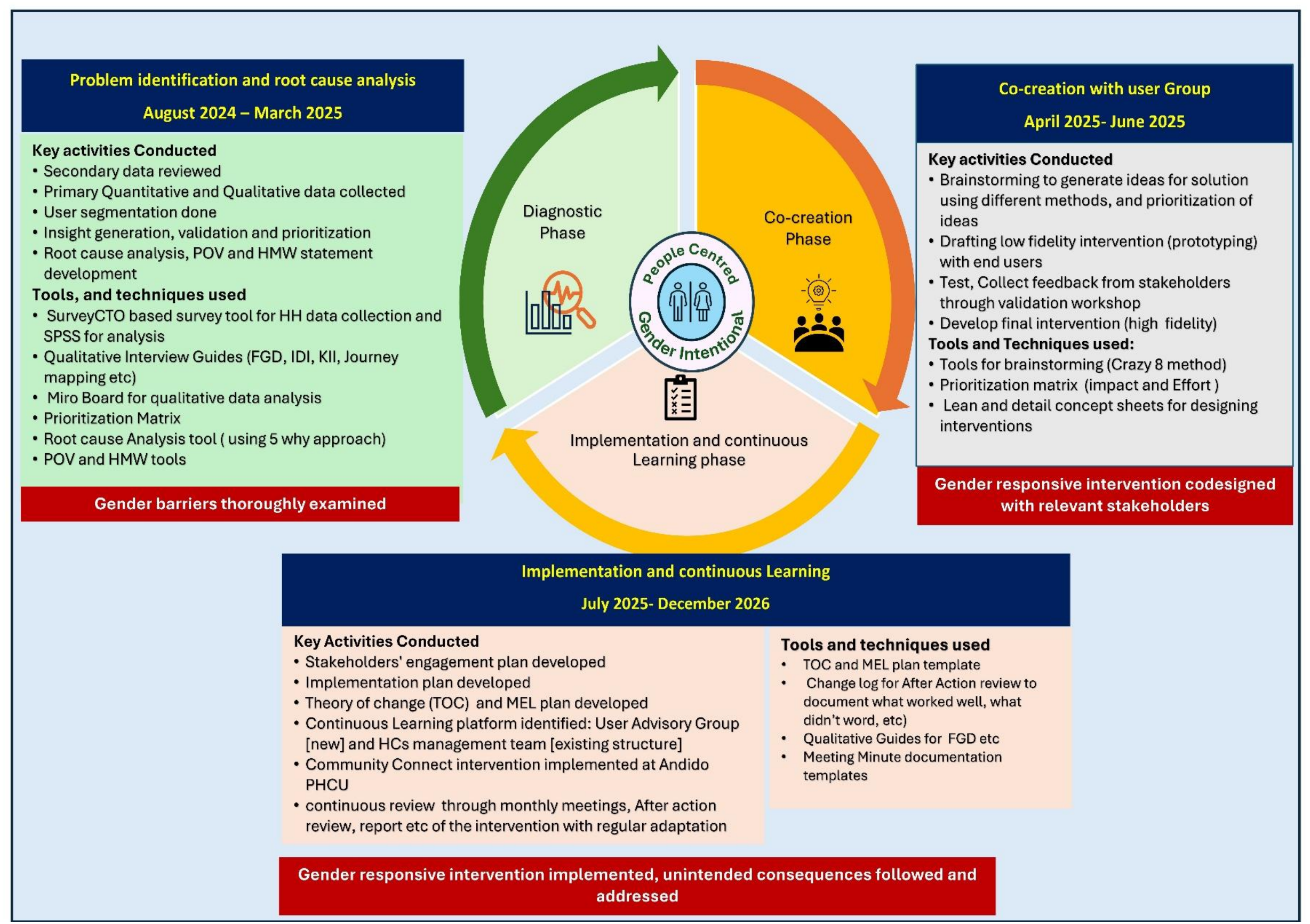
Summary of LxD implementation phases, key activities, tools and techniques.

### Phase 1: Diagnostic Phase: Understanding Drivers of ZD status in Pastoralist Context

#### Overview

Our diagnostic phase aimed to identify context-specific drivers of ZD and their root causes, with the goal of guiding onward intervention co-design. This phase involved combining quantitative assessments with qualitative data collected across key user groups (Box 3) and iteratively triangulating these insights. Below we summarize key gender-related methodologies and insights from this phase. Detailed quantitative and qualitative methodologies including participant enrolment, sampling, data collection, and analysis along with findings are provided in Supplementary Phase 1-Tables 1–4.

**Table 1.** Gender-related drivers of ZD, organized by Socio-Ecologic Model (SEM) level.

| **ZD driver** | **Summary of finding** | **Supporting evidence, with illustrative quotes and quantitative data (as available)** |
|---|---|---|
| **SEM level:** Individual |  |  |
| Women's competing domestic and livelihood responsibilities | Mothers balance childcare, domestic work, water and firewood collection, livestock and farming with sole responsibility for vaccination. | *“As mothers, we have many responsibilities at home… prepare meals… take care of the livestock and our children, including vaccination.” (FGD, zero-dose mother)*<br>“*Fathers don’t assist with chores, leading to arguments, making mothers abandon vaccination.” ZD mother* |
| **SEM level:** Household |  |  |
| Maternal responsibility for vaccination and post-vaccination care | Vaccination and after-care are treated as maternal duties; fathers contribute money and permission. | *“My responsibility is to provide the money needed for transportation and other expenses; the mother is the one who takes care of the child and takes the child for vaccination.” (FGD, ZD father)*” |
| Limited male engagement in routine child health | Fathers engage mainly when a child is seriously ill or experiences adverse events, not in routine care. | *“Unless the baby is sick, the father never takes the child to the health facility.” (FGD, ZD mother)* |
| Decision-making authority and permission | Mothers’ agency is restricted often require husbands' approval or transport money before seeking vaccination. | *“I ask my husband to go to vaccination, and if he allows it, then I take the child for vaccination.” (FGD, ZD mother)*<br>“*It should be the father’s decision*.” *ZD Mother*<br>“T*he husband is the one responsible for the family. The wife submits to the husband according to Afar culture. The husband’s decision is final.” Community representative*<br>- 38% of ZD mothers needed permission to go to the health facility for child health |
| Burden and blame following post-vaccination side effects | Mothers manage post-vaccination reactions alone and may be blamed for the child's illness.<br>Mothers describe exhaustion and emotional strain, with some fathers respond with anger and withdraw consent for further vaccination. | *“When the child develops fever or starts crying after vaccination, I am the one who has to take care of the child. My husband does not help me… Instead, I am blamed for making the child sick after vaccination.” (FGD, ZD mother)*<br>“*Between crying vaccinated children and household duties, it’s overwhelming*.” ZD mother |
| **SEM level:** Community |  |  |
| **ZD driver** | **Summary of finding** | **Supporting evidence, with illustrative quotes and quantitative data (as available)** |
| Social sanction against male caregiving in public | Men carrying young children or attending vaccination are subject to ridicule; childcare is coded as women's work. | *“Men carrying children is considered shameful, as it relates to the child pooing and peeing while the father is carrying the child, which is considered unacceptable for men.” (FGD, ZD father)* |
| Gendered access to community information channels | Men attend the gatherings where information circulates; women rely on health workers or other women. | *“Most of the information about vaccination we get from health workers or from other women, because it is the men who usually attend community meetings. We have to stay at home and take care of the household and children.” (FGD, ZD mother)*<br>- 4% of ZD caregivers report family discussion about vaccination |
| Limited use of trusted community leaders for immunization communication | Religious, clan, and kebele leadership platforms are influential but not engaged for immunization messaging. | “The men usually attend meetings with the kebele and clan leaders. If vaccination information is discussed there, they can bring the message home to their families.” (FGD, community representative) |
| No son or daughter preference | Boys and girls are reported to be vaccinated equally. | *“Both boys and girls are our children, and we treat them equally when it comes to vaccination.” (FGD, ZD mother)* |
| **SEM level:** Health services |  |  |
| Counselling gap on side-effect preparation | Counselling emphasizes vaccine administration over preparing caregivers for expected reactions and its managements.<br>Moreover, health access inequities are gendered, men’s absence in vaccination efforts compounds rural women’s exposure to, time poverty, and physical exhaustion. | *“There is fear and misconception about the side effects, particularly injection-site swelling and fever. This fear is exacerbated by inadequate communication strategies, which fail to effectively reassure parents and caretakers about the normalcy and temporary nature of these side effects.” (KII, health care worker)*<br>- Only 13% of ZD caregivers reported receiving information about post-vaccination side effects |
| Language barriers in provider–caregiver communication | Non-Afar-speaking vaccinators rely on translators, limiting mothers' understanding. | *“Because some vaccinators do not speak Afar, we have to use translators to explain the information to mothers. Sometimes the translation is not enough, and the mothers do not fully understand the information about the vaccines and the diseases they prevent.” (FGD, health care worker)* |
| No preference for provider gender | Caregivers prioritize provider competence over gender. | *“They accept vaccination form both genders, and they also do not usually object to being vaccinated by a male or female health worker. They look it into the skills rather than the gender ” (FGD, health care worker)* |

**Table 2.** User-group needs and gender-responsive intervention design features for Community Connect for AEFI Response.

| **Intervention feature** | **Gender-responsive considerations** |
|---|---|
| Continuous learning platform: User Advisory Group (UAG) | **Need:** Caregivers and community representatives called for stronger involvement of trusted local actors in immunization promotion, and for the intervention to remain community-owned with a continuous platform for learning and adaptation.<br>**Design:** The UAG is therefore composed of caregivers, health workers, Health Extension Workers, community volunteers, religious leaders, and kebele leaders. This composition recognizes trusted leaders' influence over household/community norms — including norms around fathers' involvement, maternal decision-making, and shared responsibility for vaccination — and ensures that both women and men are represented within intervention governance itself. |
| Culturally adapted pictorial facilitation materials | **Need**: User groups requested simple, visual materials that could be understood across communities with varying literacy levels.<br>**Design**: The materials are designed to make shared parental responsibility for child vaccination visible and socially acceptable, depicting both mothers and fathers as active participants in vaccination — seeking information, discussing post-vaccination side effects, supporting male engagement in vaccinations. The design also included pre-testing with caregivers including both mothers and fathers—as well as health care workers, community representatives, and religious leaders to assess the contextual relevance and acceptability of the messages, with their feedback used to refine the illustrations, language, and content before finalization. |
| ZD family identification and linkage | **Need:** Community representatives emphasized the need to improve identification of eligible families, particularly given the challenges mobility posed to routine case-finding.<br>**Design:** The design places responsibility for identifying zero-dose children and linking families to vaccination services with community actors, including male leaders and volunteers, rather than relying primarily on mothers to recognize the need for vaccination and independently initiate contact with the health system. This responds to the gendered expectation that mothers should always carry the primary responsibility for bringing their children for vaccination. |
| Separate support groups for mothers and fathers | **Need:** Mothers and fathers independently prioritized peer-support platforms during co-creation.<br>**Design**: The design therefore provided parallel, gender-matched spaces where women and men could discuss vaccination, childcare, household responsibilities, and post-vaccination side effects in settings that enabled open discussion of their experiences and concerns. Conducting the sessions in parallel allowed both caregivers to receive consistent information while maintaining safe spaces for women and men to raise issues that they might be less comfortable discussing together. The approach was intended to address information gaps and gender-related household barriers while strengthening shared parental responsibility for childhood vaccination. |

**Table 3.** Gender-related changes and persistent gender dynamics following implementation, by socio-ecological leve.

| **Gender dimension** | **What the intervention sought to address** | **Evidence of change** | **What persisted** | **Gender implication** |
|---|---|---|---|---|
| **SEM level: Individual** |  |  |  |  |
| **Women's voice** | Limited opportunity for mothers to articulate caregiving burdens or influence vaccination discussions. | Mothers used support groups to discuss caregiving burdens, share experiences, and advise other caregivers. Some referred other zero-dose families to the intervention. | Some women continued to regard male authority as legitimate, and had limited options when husbands opposed vaccination.<br>*“If a husband says no, it's final.” (FGD, mother)* | Women's agency showed signs of strengthening but remained constrained by prevailing household norms, including norms held by women themselves. |
| **SEM level: Household level** |  |  |  |  |
| **Caregiving responsibilities** | Mothers' disproportionate responsibility for childcare and post-vaccination care. Maternal emotional labour, soothing children, enduring blame, and managing anxiety is a significant but invisible barrier to vaccine completion) | Fathers and Mothers reported accompanying children for vaccination, soothing children experiencing side effects, fetching water, and helping with household tasks.<br>*“Before, when I was cooking, he would not take the child for vaccination. Now, he takes the child himself while I am cooking.” (FGD, mother)*<br>*“When we husbands fetch firewood or water, women feel very happy.” (FGD, father)* | Some fathers continued to describe these activities as “helping” their wives rather than as shared responsibilities, leaving the arrangement discretionary. | Behaviour changed within existing gender expectations; greater participation did not necessarily mean redistribution of gender roles. |
| **Household conflict** | Blame directed at mothers when children experienced post-vaccination side effects. | Mothers and fathers described that the blame and disputes following post-vaccination side effects significantly deceased.<br>*“He used to get angry, but now he supports me, and there are no more fights.” (FGD, mother)*<br>*“What we were fighting over is now over, because both of us learned together.” (FGD, father)* | Reduced conflict appeared to operate largely through shared understanding and information | Gender-inclusive training creates shared understanding, reduces domestic tension, and increases joint responsibility for children’s health |
| Vaccination decision-making | Women's limited influence over whether and when children were vaccinated. | Fathers became more engaged in discussing vaccination and in arranging transport and follow-up.<br>*“If I go far for work, I arrange transport and help her take the child to be vaccinated.” (FGD, father)* | Some fathers continued to describe vaccination decisions as ultimately belonging to them.<br>*“The husband is the one responsible for the family… The husband's decision is final.” (FGD, mother)* | Participation changed more readily than authority. Increased male engagement should not automatically be interpreted as increased gender equity in decision-making. |
| **SEM Level: Community** |  |  |  |  |
| Community expectations of men | Social expectation that childcare and vaccination were women's responsibilities. | Some fathers became visible examples of supportive caregiving and encouraged other men to support vaccination.<br>*“My neighbour's wife was making injera, and her husband said, ‘I'll take my daughter myself,' and he did. That's a big change.” (FGD, father)*<br>Women appreciate these changes deeply:<br>*“It is considered odd behaviour in our society, but I am so grateful.”( FGD Mother)* | Ridicule of men performing childcare persisted, policing the boundary of acceptable male behaviour.<br>*“When I took my child for vaccination, people asked, ‘Is the mother dead?'” (FGD, father)*<br>*“A neighbour came and saw my husband washing clothes and said it was taboo. ” FGD, Mother)*<br>*“Men were asking me why I was doing women’s work like this. They made me feel ashamed and uncomfortable for taking care of my child.” FGD, father* | When men are included in public health discussions, they begin to internalize shared parental responsibility, reducing domestic conflict and reshaping traditional gender roles. Norm change was emerging but fragile, requiring reinforcement from trusted community actors — in this case religious leaders, who framed spousal support as consistent with family and religious duty. |
| **SEM Level: Health services** |  |  |  |  |
| Health service delivery | Counselling that prepared caregivers for vaccine administration but not for what followed, compounded by language barriers affecting mothers in particular. | Health workers described revising their assumptions about the primary barrier to vaccination, from transportation to fear of side effects and inadequate communication. Co-facilitation by Afar-speaking User Advisory Group members reduced reliance on translators. | Counselling remained delivered predominantly to mothers, who were the caregivers routinely present at service points. | Supply-side change supported the household-level shift, but reaching fathers still depended on the community platform rather than on the service encounter itself. |

**Table 4.**
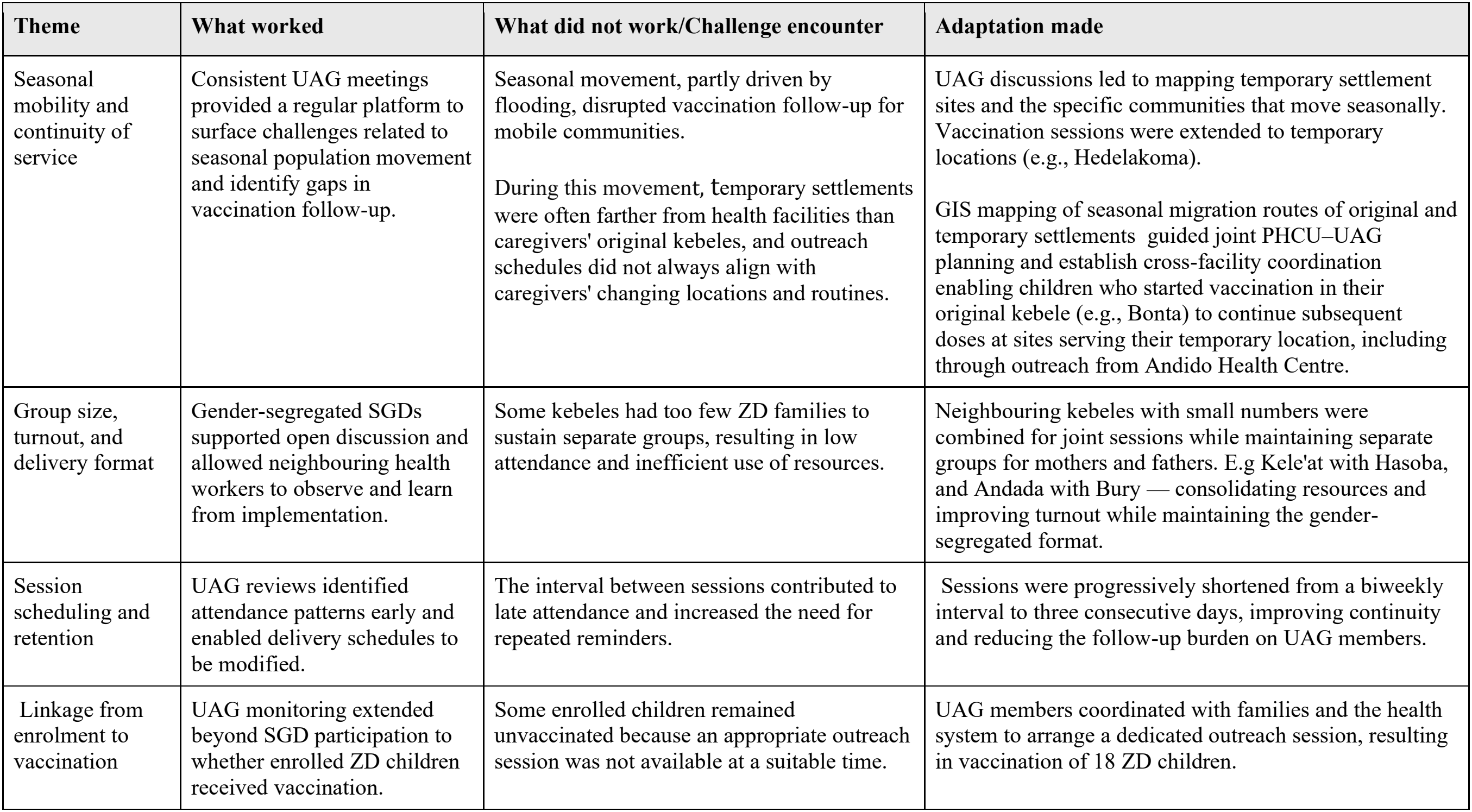
Examples of implementation challenges and adaptations through continuous learning.

##### Box 3: User Groups included as part of ZDLA implementation in Haruka, Afar, Ethiopia

**User groups** were stakeholder segments identified through the diagnostic process based on shared experiences, roles, barriers, and influence within the RI system. They were used to ensure that the voices of key actors affected by, delivering, influencing, or overseeing vaccination services were represented in the diagnosis, co-creation, and implementation processes.

- **ZD mothers:** Primary caregivers of ZD children who carried substantial day-to-day responsibility for seeking vaccination and caring for children following vaccination.
- **ZD fathers:** Caregivers whose roles in household decision-making, financial support, and resource allocation could influence whether and when children were vaccinated.
- **Health care workers:** Including facility-based health care providers, vaccinators, and Health Extension Workers (HEWs) responsible for vaccine administration and caregiver counselling, community-level health education, outreach services, and linkage to vaccination services.
- **Community Leaders:** Including kebele and clan leaders and community volunteers. These actors supported community governance and mobilization, household identification of zero-dose children, and engagement of caregivers with vaccination services.
- **Religious leaders:** Influential community figures whose engagement, and endorsement could shape household and community perceptions and acceptance of vaccination and other health interventions.
- **EPI and Health managers:** District- and facility-level immunization program actors responsible for planning, resourcing, coordinating, and overseeing RI service delivery.

#### Gender-responsive methodologies, data collection, and analysis

To promote gender intentionality during qualitative data collection, all focus-group discussions (FGDs and in-depth interviews (IDIs) with mothers and fathers were facilitated by gender-matched interviewers and translators, with women’s sessions conducted by women and men’s sessions by men. Translators were from the participants’ cultural and community backgrounds, enabling interpretation of local norms and experience rather than language alone. Practical arrangements were also made to support women’s participation, particularly mothers attending with young children. Sessions were scheduled at times and locations that were convenient for participants, and mothers were allowed to attend with their children and take breaks as needed to provide care during the discussions. These arrangements helped minimize practical barriers to participation. We used the UNICEF gender analysis framework to examine how gender norms, roles, and power relations shaped caregivers’ vaccination decisions, access to information and services, and interactions with the health system (Table 1).^23,49^ Driver prioritization and participatory root cause analyses (RCAs) then occurred, as supported by stakeholder workshops inclusive of all user groups (Box 3). During this process, 12 total drivers were prioritized (two per user group), followed by RCAs conducted by user groups to identify the underlying system, community, and behavioural factors contributing to ZD status. Each group then proposed ideas to address identified root causes, of which were brought to the co-design phase (Supplementary Table 5).

#### Gender-related drivers of ZD and their root causes as identified through data triangulation, participatory RCAs, and user-group led prioritization processes

In the household survey (n=258), 21% of children were zero-dose (ZD). ZD households had lower engagement with health services than fully vaccinated households, including antenatal care (28% vs. 73%), postnatal care (8% vs. 34%), and facility delivery (9% vs. 39%; all p<0.001). Fewer ZD caregivers intended to vaccinate their children (57% vs. 92%), and they perceived greater barriers to accessing (60% vs. 20%) and affording vaccination (47% vs. 12%). They were also less likely to have received information on side effects (13% vs. 75%) or discussed vaccination within the family (4% vs. 26%). ZD status therefore reflects not only limited vaccination intent, but broader disengagement from health services compounded by access, affordability, and information barriers (Supplementary Tables 1–2).

Drawing on the qualitative assessment, ZD mothers described vaccination as one of many responsibilities managed alongside childcare, household work, and livelihood activities, while fathers were more commonly described as responsible for providing financial support, transport, or permission rather than participating directly in vaccination or post-vaccination care. ZD mothers also bore much of the physical and emotional burden when children experienced post-vaccination reactions such as fever, swelling, or prolonged crying, often alongside disrupted sleep and competing household responsibilities. These experiences generated tension within households. ZD mothers reported being blamed by husbands for “making a healthy child sick,” particularly when a child’s symptoms disrupted household routines and sleep, and some described husbands withdrawing support for further vaccination. As one ZD father explained, after several nights of a child crying*, “I became very angry and told her that we should not vaccinate our children ever again.”* All together, these findings show that concerns about post-vaccination side effects extended well beyond what ZD caregivers knew or perceived about vaccines; it was also shaped by who provided care, who made decisions, and how the consequences of vaccination were experienced within the household.

Participatory RCAs by user groups surfaced important root causes of these experiences (Supplementary Table 5), with three related to post-vaccination side effects: 1) limited means to learn about management options (ZD mothers); 2) no channels to receive vaccination information (ZD fathers); and 3) challenges with providing adequate side effect counselling, due in part to lacking the materials and resources to do so.

### Phase 2: Co-creation Phase: Designing a Gender-Responsive Intervention

Drawing ZD insights generated during the diagnosis phase, structured co-creation workshops were conducted with all user groups (Box 3) to develop interventions that would 1) address prioritized root causes of ZD; and 2) be feasible to implement within the pastoralist context and existing health system capacity. Prioritized intervention concepts were developed into low-fidelity prototypes using lean concept sheets and presented for structured feedback during a stakeholder workshop involving participants from national, regional, woreda, facility, and community levels (Supplementary Figure 1). One co-designed intervention, Community Connect for AEFI Response (Figure 2), brought together multiple elements into one community-based platform: a gender-segregated, parallel caregiver support-group discussions (SGDs) and mechanisms to identify and link zero-dose families to the SGD sessions and vaccination services (Table 2). Key enabling components included ongoing engagement of community and religious leaders, using culturally-tailored communication material (Job Aid), and establishing continuous learning (CL) platforms and mechanisms supported by a User Advisory Group (UAG) (Supplementary Box 1), regular FGDs with caregivers, and After-Action Reviews (AARs); further detail about CL activities (Supplementary Table 6).

**Figure 2.**
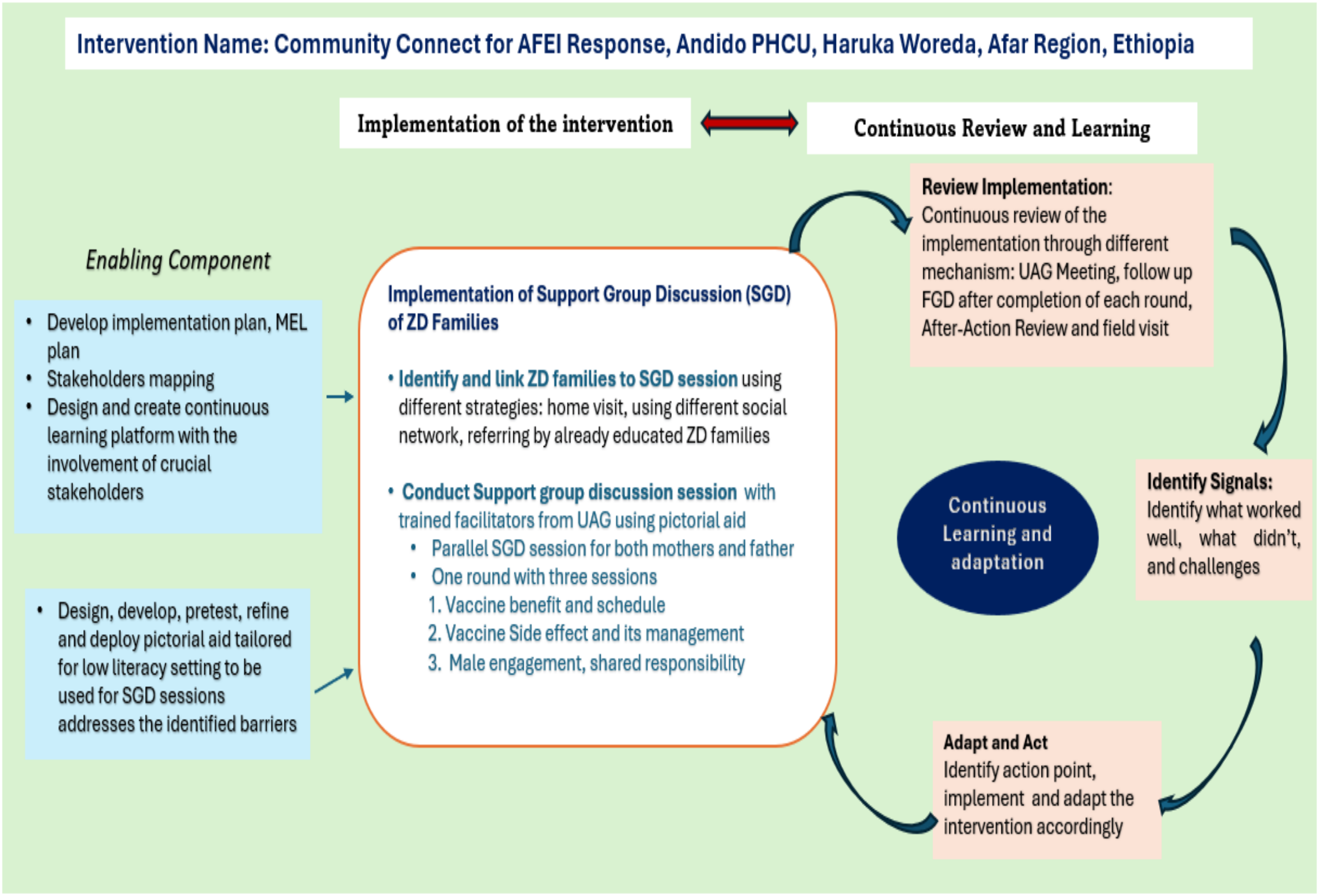
Community Connect for AEFI Response: intervention components, delivery model, and continuous learning cycle.

Furthermore, theory of change (TOC) was developed to map how the intervention components were expected to contribute to improved caregiver engagement, shared responsibility for childhood vaccination, and ultimately reduced ZD prevalence. A monitoring, evaluation, and learning (MEL) plan was developed to track progress along these pathways, with indicators (Supplementary Figure 2 and Supplementary Table 7).

### Phase 3: Implementation and Continuous Learning

The iterative implementation of Community Connect for AEFI Response began in July 2025, with intervention monitoring and LxD documentation occurring through December 2025 as part of the broader ZDLA initiative. Selected activities and implementation outcomes are summarized below (Box 4), with more detail available in the supplementary materials (including the full implementation protocol [Supplementary Tables 8 and 9].

#### Intervention materials, refinements, and training

A visual-based job aid was initially drafted by the ZDLA team with government staffs to guide support group discussion (SGD) sessions combining illustrations, key messages, and discussion prompts (Box 4). The job aid was pre-tested qualitatively with key user groups (ZD mothers and fathers, frontline health workers, and community leaders to assess comprehension, cultural and contextual acceptability and potential behavioural influence. Based on the findings, revisions were made (Figure 3). Key refinements examples included replacing generic illustrations with images reflecting Afar clothing and pastoralist settings; simplifying the sequence of visual/text messages; adding bilingual text in Afar and Amharic; and strengthening the depiction of fathers’ involvement in childcare and vaccination decision-making.

**Figure 3.**
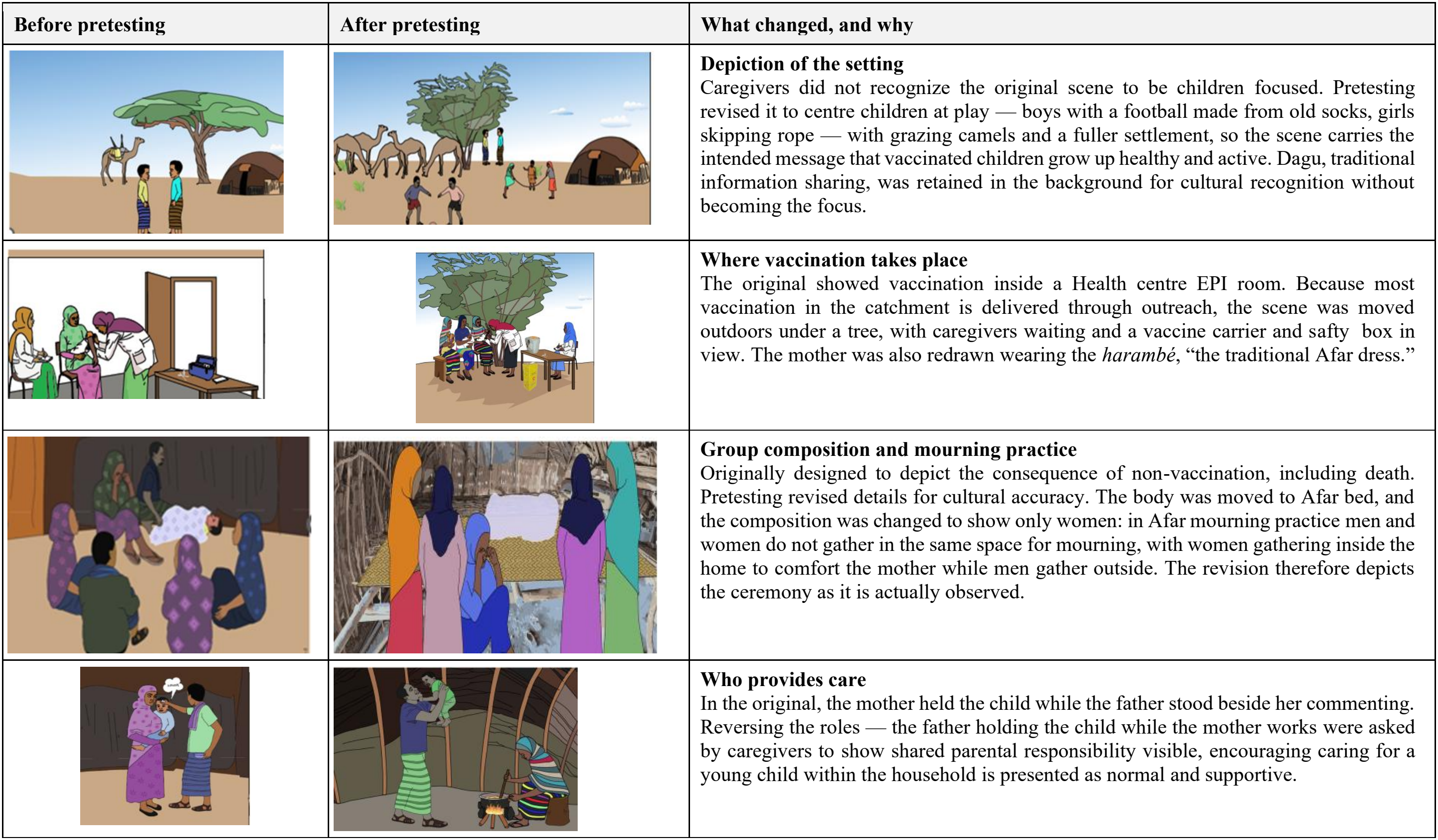
Example revisions to the pictorial job aid following pretesting with caregivers, health workers, and community and religious leaders.

The pre-tested job aid was then finalized by the ZDLA team for use during the SGDs. The content and structure of the SDG three sessions, together with the facilitation contents are presented in (Box 4). UAG facilitators (Box 3) participated in a one-day interactive orientation led by the Woreda health office (WoHo) and ZDLA team. The orientation covered facilitation skills, identification and enrolment of ZD families, linkage to SGDs, and use of the revised job aid. It combined presentations, role-play, practical demonstrations, and peer feedback. During implementation, facilitators received ongoing coaching and supervision from the WoHo and the ZDLA team and participated in reflection and learning activities to identify emerging challenges and adapt implementation in response to community feedback.

##### Box 4: Overview of Community Connect for AEFI Response support group discussions

**Intervention summary**: The support group discussion (SGD) sessions provided a participatory platform focusing on the benefits of vaccination, management of post-vaccination side effects, and male engagement and shared parental responsibility. The sessions used a pre-tested bilingual pictorial job aid and were facilitated by trained UAG members.

**Facilitation materials:** A bilingual pictorial job aid in Afar and Amharic, in which each page pairs an illustration with a single key message and a set of discussion questions was used. The job aid opens with a standard facilitation protocol — welcome, statement of purpose, participatory setting of ground rules (respect, confidentiality, one person speaking at a time), clarification of the facilitator’s role, and participant introductions by kebele — so that sessions were delivered consistently across rounds and facilitators. Facilitators were instructed to elicit participants’ own responses before delivering key messages.

**Facilitators**: Trained UAG facilitators, supported by health care workers for technical clarification and by Health Extension Workers for community linkage.

**SGD rounds**: Each round comprised of three sessions delivered over three consecutive days.

**Session 1 — Benefits of childhood vaccination and the RI schedule**

- *Discussion questions:* Which diseases does vaccination prevent? What benefit does vaccination bring to a child’s life? What differences are there between vaccinated and unvaccinated children? Where and when is vaccination given? Why is it useful to keep the vaccination card?
- *Key messages:* Vaccinated children grow up healthy and are protected from diseases such as measles, polio, and whooping cough. Unvaccinated children remain exposed to preventable illness and may become seriously ill. Vaccination sessions are also an opportunity to receive key health messages and advice on protecting the child’s health.

**Session 2 — Recognition and management of vaccination side effects, including when to seek care**

- *Discussion questions:* What symptoms may children show after vaccination? How should caregivers respond when a child develops side effects? When should a child be taken to a health facility? What do parents currently do to relieve symptoms, including customary and traditional practices?
- ***Key messages:*** Side effects do not appear in every child, and their absence does not mean the vaccine has not worked. Where no symptoms appear, normal childcare and breastfeeding should continue. Where symptoms do appear — most commonly mild fever, irritability, crying, or swelling at the injection site — they are usually manageable at home: cool the child using a clean cloth dipped in lukewarm water, and continue breastfeeding. The session also covers when symptoms warrant taking the child to a health facility.

**Session 3 — Male engagement, shared parental responsibility, and joint decision-making**

- ***Discussion questions:*** Whose responsibility is it to have children vaccinated? What does fathers’ participation in vaccination currently look like? What benefit does fathers’ The session was framed around the locally resonant concept of the “wise father” and the importance of shared parental responsibility for child vaccination. A pictorial comparison of a wise father and a non-wise father was used to stimulate discussion and encourage participants to reflect on different forms of fathers’ engagement in vaccination.
- ***Key messages:*** The session built on an existing local ideal of good fatherhood and qualitative findings on fathers’ responses and engagement in child vaccination. A wise father was described as one who actively involves the mother in discussions and decisions about vaccination, reminds her of the child’s next vaccination date, and takes steps to ensure that the child is protected from vaccine-preventable diseases.

**Implementation outcomes**: Four main outcomes were tracked for intervention monitoring:

- Caregivers’ understanding and management of post-vaccination side effects;
- Gender-related changes in caregiving, household relations, and vaccination decision-making;
- Strengthened community–health-system collaboration and community ownership; and
- Vaccination of previously zero-dose children through linkage to existing vaccination services

#### Intervention implementation outcomes

This section highlights key successes, challenges, and adaptations during implementation of Community Connect for AEFI Response intervention. Outcomes were assessed using multiple data sources, including post intervention FGDs with caregivers enrolled in SGD, SGDs discussion notes, UAG meeting minutes, After-action review notes and routine health facility reports on the number of vaccinated ZD children, which informed ongoing learning, adaptation, and implementation improvement (Supplementary table 6 and 11).

Five rounds of SGDs with 15 sessions (Box 4) were conducted across the six kebeles with a total of 214 caregiver participants (111 ZD mothers and 103 ZD fathers). Enrolment deliberately paired spouses so both parents attended the same round, one in the mothers’ session and the other in the fathers’ session running in parallel. Eighty-seven couples attended together (78% of all participants), with the remainder including widowed or divorced caregivers, as well as households in which only one spouse was available during a round. Variations in couple participation were largely driven by contextual factors such as seasonal mobility, livelihood demands (including cattle herding and labor migration), widowhood, and marital structures (Supplementary Table 10).

#### Caregivers’ understanding and management of post-vaccination side effects

Following the SGDs, mothers and fathers described a greater ability to distinguish expected side effects from symptoms requiring further assessment and to respond appropriately. Mothers reported replacing practices they had previously used to manage vaccine side effects, including applying salt or hot water bottles to injection sites, washing children in salted water, and applying crushed adult medicines: “*We thought we were helping, but now I see we were making things worse*.” Mothers also reported that they were able to manage side effects with warm compresses, continued breastfeeding, symptom monitoring, and referral when symptoms did not resolve. Fathers similarly described having greater confidence in managing side effects and supporting their families: *“I blamed my wife when the child cried. I didn’t understand the vaccination side effects.” (FGD, father enrolled in SGD)*.

These findings indicate that the intervention improved practical understanding among both caregivers, creating a shared basis for responding to post-vaccination side effects. Furthermore, the intervention also appeared to reshape how caregivers understood the purpose and value of vaccination. Fathers described changes views of vaccination changing, from primarily as protection against individual illness alone to recognizing its wider contribution to healthy children and reduced transmission within the community: *“Vaccination helps in creating healthy citizens. It not only helps in protecting children from diseases… it prevents illnesses from transmitting to other children as well” (FGD, father enrolled in SGD).*This broader understanding was accompanied by greater recognition of the importance of completing the full vaccination schedule, with one father noting that caregivers previously *“didn’t care if we stopped midway”* but now understood the difference between children who complete their vaccinations and those who do not. These shifts also extended to household priorities, as caregivers described placing children’s vaccination and health ahead of competing short-term household tasks. Together, these accounts suggest a shift from episodic or partial engagement with vaccination toward viewing it as a sustained investment in children’s health and a shared household responsibility. "*We used to prioritize household work over everything. Now we prioritize our children’s vaccinations and health. We’ve stopped valuing short-term tasks over long-term health benefits." (FGD, father enrolled in SGD)*.

#### Gender-related changes in caregiving, household relations, and vaccination decision-making

Over 6 months of intervention implementation, changes in information sharing, caregiving practices, and household interactions occurred, while decision-making authority and broader gender norms had less pronounced changes (Table 3). A central finding was that providing mothers and fathers with the same information directly created a basis for changes in household interactions. Knowledge about post-vaccination side effects and its managements became shared rather than concentrated with one caregiver, helping caregivers interpret and manage side effects with greater confidence. This appeared to have effects beyond knowledge itself, particularly where uncertainty had previously contributed to blame, conflict, and withdrawal of support for further vaccination. These findings therefore suggest that parity of information acted as an enabling mechanism for shared caregiving, rather than information alone being the outcome. The changes in caregiving participation were also more pronounced than changes in formal decision-making authority. Fathers increasingly participated in vaccination, post-vaccination care, and household tasks, and some extended this role into peer support and community engagement. In some cases, these changes appeared to extend beyond vaccination into roles and tasks that had previously been understood as women’s responsibilities, suggesting early signs of broader shifts in gendered caregiving practices (Box 5). However, fathers continued to be described as the primary or final decisionmakers in vaccination decisions in some households-To understand what changes emerged during implementation regarding gender dynamics, we examined reported changes and persistent gender-related constraints across individual, household, community, and health-service levels. Table 3 presents the gender dimensions the intervention sought to address, reported evidence of change, and gender dynamics that persisted. These findings reflect the experiences and perspectives of caregivers and implementers rather than validated quantitative outcome measures (see Limitations).

##### Box 5. Cascading effects: when men took on tasks beyond vaccination

In this pastoralist setting, women’s work—childcare, domestic tasks, water and firewood collection, food preparation, livestock care and building temporary shelters when households relocate—sits alongside sole responsibility for taking children for vaccination. Following the support group discussions, caregivers described fathers taking on some of these tasks.

*“When we move to this site he helped in building the house, which never happened before, so I am so grateful.” FGD, mother*

*“When we husbands fetch firewood or water, women feel very happy.” — FGD, father*

Shelter-building carries far greater physical and social weight than fetching water and had previously been understood as belonging to women. That fathers extended their involvement beyond the intervention’s immediate content suggests that it shifted not only what caregivers knew about vaccination and side effects, but also how caregiving responsibility was understood and enacted.

Importantly, these changes extended into practical tasks that were visible to the wider community, where men’s involvement had previously been unusual. The intervention therefore appears to have generated a broader redistribution of caregiving responsibilities, with potential effects reaching beyond vaccination to everyday household labour and gendered expectation.

Intervention implementation also showed that changes at the household level could lead to unintended consequences at the community level. For instance, fathers who adopted caregiving roles publicly that were previously associated with women sometimes experienced ridicule from other men. In response, the UAG worked with religious leaders to frame spousal support and childcare as consistent with family and religious responsibilities. Sharing these messages at sermons helped make emerging caregiving practices more socially acceptable.

#### Community and health-system outcomes

Implementation strengthened the role of community structures as an intermediary between families and the health system. UAG members, community and religious leaders moved beyond mobilization to support identification of zero-dose families, supporting SGD and linking caregivers with existing vaccination services. Participation also generated an emerging peer role for some mothers, who began sharing vaccination information and referring other zero-dose families. These changes suggest that the intervention strengthened community ownership and the functioning of the community–health-system interface, rather than creating a parallel delivery structure

#### Vaccination of zero-dose children

Over the six-month implementation period (July-December 2025), 180 previously zero-dose (ZD) children received Penta1 through existing health services following support group discussion sessions. This represented 32% of the estimated zero-dose child population in the intervention area [Based on the household survey, the estimated 12-59 months ZD children in the Andido PHCU catchment was 571].

#### Continuous learning and adaptive implementation

Implementation was treated as an iterative process rather than a fixed delivery model. The UAG provided a regular mechanism for reviewing attendance, community mobility, session delivery, and linkage to vaccination, allowing emerging implementation challenges to be identified and addressed during delivery (Table 4). For instance, as families to temporary settlements with their livestock, the UAG quickly adjusted SGD sessions and outreach linkages to better align with caregivers’ changing routines and locations. These adaptations illustrate how continuous community–health-system feedback helped maintain intervention feasibility in a mobile pastoralist setting.

#### Potential for sustainability and scale beyond ZDLA implementation period

After ZDLA implementation period ended in December 2025, UAG members continued identifying ZD caregivers through their routine community interactions. Furthermore, the pictorial job aid remained in use, and gender-responsive education on vaccination and side-effect management was folded into the pregnant and lactating women’s conferences (PLMC) already convened in Haruka. Following field observations of intervention implementation and participating in an AARs in October 2025, another adjacent woreda health team in Afar, from Amibara, expressed interest in adopting similar LxD approaches to address immunization challenges beyond ZD. The woreda intended to leverage its own resources and integrate the approach into RI activities.

These experiences suggest potential for sustaining and adapting key elements of the approach through existing community and health-system platforms, although sustained implementation at scale has yet to be demonstrated. In particular, replicating the volume and intensity of SGD delivered through the intervention may be challenging without continued technical and financial support. Sustainability and expansion would therefore require simplifying the implementation model while retaining its core gender-responsive and CL principles. Key considerations include: (1) consolidating session schedules and reducing volume of discussions, as tested through continuous learning (Table 4), to reduce demands on volunteer facilitators and supporting health workers; (2) integrating key intervention messages, including vaccine benefits, post-vaccination symptoms and their management, father engagement, and gender-responsive practices, into existing platforms such as PLMC ; (3) Embed a recurring review of what worked, what failed, and what to adapt into routine health-system meetings, backed by structured community feedback mechanisms and a closed loop that reports changes back to communities. (4) securing modest, predictable resources for job-aid re-production at additional implementation sites, refresher training, and periodic supervision of UAG facilitators.

Furthermore, Implementation across sites generated practical lessons on adapting LxD across contexts and thematic areas, showing which core HCD, gender-intentional, and CL elements to keep while streamlining processes and reducing parallel demands. These lessons informed the development of a leaner LxD guide by the ZDLA team^50^ , which outlines how to adapt the approach and embed its core elements into existing health-system workflows and reviews

#### Implementation Lessons Learned

This program case study illustrates how gendered household dynamics influenced caregivers’ experiences of childhood vaccination and contributed to ZD status in Haruka, Afar region, with mothers managing post-vaccination side effects alone while fathers held decision-making authority without adequate information. Participatory RCAs reframed fear of adverse events as a gendered issue, leading to a co-created intervention—Community Connect for AEFI Response—which paired caregivers from the same household in gender-matched support groups linked to RI services. Implementation outcomes suggested that the intervention influenced gender through three interconnected pathways: shared information reduced uncertainty and household conflict; increased paternal participation redistributed aspects of caregiving; and community reinforcement made emerging changes in men’s behaviour more socially acceptable. However, these changes occurred largely within existing structures of household authority, meaning that changes in behaviour and responsibility were more evident than changes in decision-making power. Drawing on implementation experience, we highlight key lessons learned as follows.

### Key lessons learned through LxD implementation

#### Root cause analyses reframed fears about side effects as gendered barrier to vaccination

A key lesson was that caregiver fears of post-vaccination side effects, a documented contributor to ZD status in Ethiopia’s pastoralist regions,^28^ have root causes in gendered relational dynamics within households. Participatory RCAs with ZD mothers and fathers showed that the issue extended beyond limited knowledge or perceived risk: caregivers lacked a shared space to discuss vaccination and post-vaccination care, leaving mothers to manage symptoms largely alone while fathers reported having “no awareness” of what to expect or how to provide support. Applying a gender lens during RCAs therefore shifted the framing from an information gap among caregivers to a relational between caregivers, enabling the intervention to address a household dynamic contributing to zero-dose status.

#### Equitable access to the same vaccination information can change household responses

Reducing household tension around post-vaccination side effects required more than counselling mothers alone. Providing mothers and fathers with the same, practical information about expected side effects and their management helped reduce uncertainty, blame, and misunderstanding. The experience suggests that the important mechanism was not simply increasing the amount of information, but ensuring equitable access to information across caregivers, enabling parents to respond to post-vaccination symptoms with greater understanding and shared responsibility. This is consistent with evidence that male-engagement interventions in maternal and newborn health affect not only care practices but the couple relationship itself,^51^ and with the distinction drawn in that literature between informing men and merely securing their permission^52^. This suggests that immunization communication should consider how information is accessed and shared within households, rather than assuming that information provided to one caregiver will always translate into shared understanding and support, which is conventionally directed at whichever caregiver accompanies the child, usually the mother.

#### Increased male participation does not necessarily change vaccination decision-making

Engaging fathers and mothers from the same household helped promote shared understanding about vaccination and post-vaccination care at home—and many positive signals occurred, with fathers increasing their participation in vaccination visits, post-vaccination care, and household tasks beyond vaccination-related activities (e.g., chores, childcare in general). Yet this greater participation and shared caregiving did not necessarily change who was understood to hold final say over vaccination decisions. The distinction matters for how gender-responsive outcomes are interpreted. Increased male engagement is meaningful progress, but it does not automatically signal a shift in household decision-making authority. Vaccination decision-making authority and male participation should therefore be assessed as distinct outcomes not to overstate the outcomes.

#### Community empowerment and engagement are essential for addressing gender-related barriers to immunization

The intervention demonstrated that overcoming deeply rooted gender norms and social barriers cannot be achieved through health system actions alone. Meaningful engagement of diverse community groups, including caregivers themselves, community leaders, religious leaders, and other influential actors, fostered acceptance, ownership, and collective action. Community voices, testimonies, and active participation contributed to increased service uptake and supported the sustainability of gains. This experience highlights that community-centred approaches are a critical component of efforts to reduce persistent immunization inequities.

#### Anticipating and responding to unintended consequences of changing gender norms is critical for more durable change

Changing caregiving practices can generate new social pressures even when the change is positive for vaccination. Fathers who became more visibly involved in childcare and vaccination sometimes experienced ridicule from other men due to prevailing cultural norms within the community. Working through religious and community authority to shift norms rather than addressing individual behaviour alone is consistent with guidance on men’s engagement in nurturing care^53^. Gender-responsive interventions should therefore consider not only how to encourage new behaviours, but also the social norms that may enable or constrain those behaviours. This highlights the importance of planning for social sanction against early adopters and identifying supportive actors and environments for the new behaviour.

#### Continuous learning is essential for adapting gender-responsive interventions

Embedding CL within intervention implementation helped to identify emerging challenges and adapt delivery in response to community experience. UAG discussions, caregiver feedback and implementation review informed changes to session scheduling, group organization, community engagement, and linkage to vaccination. Critically, it was CL rather than the original design that surfaced unintended consequences for men. The experience suggests that gender responsiveness should not be treated as a one-time design feature or assessment; it requires an iterative process that allows programmes to identify how interventions are experienced differently by women and men and track and respond to unintended consequences as they emerge

### Recommendations

Drawing from our implementation experience and lessons learned, we offer some recommendations for consideration to help design and implement gender responsive immunization and other health interventions which can ultimately contribute to improved vaccination uptake and health service.

#### Program level

First, most existing immunization guidelines lack detailed, actionable guidance on how to integrate gender intentionality into RI planning and monitoring. As such, developing and integrating context-specific guidance and tools that can help identify gender related barriers such as (access, HH decision making power, resource availability) would help translate gender-responsive principles into routine programme workflows, with clear and measurable indicators applicable at facility and sub-national levels while considering global guidelines and contexts (e.g. IA2030). We also recommend a follow-on study to test practical tools enabling frontline health workers to identify gendered barriers and implement gender-responsive action plans.

Second, program managers should assign each gender-related finding from diagnostic/gender analyses to a named actor and a routine workflow (e.g., a specific line item in facility micro plans or supervision checklists), rather than listing barriers in a report without a designated follow-up mechanism. Explicitly assigning this responsibility moves gender responsiveness from a one-off assessment into a standard component of routine program implementation. Third, co-designing communication tools and materials with community members, and tailoring them to local literacy levels, cultural contexts, and gender norms ensures interventions remain locally grounded and relevant.

Fourth, embedding practical gender-responsive competencies into routine capacity-building for frontline health workers—through on-the-job training, foundational LxD training, co-creation, and culturally and linguistically appropriate communication materials helps them identify and address gender-related barriers, as they are the primary interface shaping caregivers’ vaccination experiences and engagement In addition, integrate gender-related immunization barriers as regular agendas into existing community platforms such as community dialogues, PLMC, development team meetings, to engage caregivers and religious /community leaders in identifying local barriers, discussing solutions, and reviewing progress. Using established structures supports ongoing participation and adaptation without creating parallel mechanisms.

#### Service delivery level (e.g., health facilities)

First, integrate gender analysis into routine RED/REC microplanning using structured root-cause tools such as the 5 Whys or fishbone analysis to identify underlying gender barriers and translate them into context-specific actions gender-responsive each cycle. This ensures microplans go beyond access and knowledge to address gender norms, household roles, and decision-making dynamics affecting caregivers’ ability to seek and obtain vaccination services.

Second, embed gender-responsive dimensions into existing Continuous Quality Improvement (CQI) to track and address gender barriers routinely for example, existing indicators on interpersonal communication (IPC) could capture whether vaccinators address both mothers’ and fathers’ distinct concerns, while indicators on community engagement could track the participation of both parents in dialogue sessions. Existing monitoring processes could also document the extent to which identified gender-related barriers are addressed through planned actions. This integrates gender monitoring into existing systems without creating parallel reporting requirements.

Third, incorporate structured LxD review cycles into existing health-system platforms, such as performance monitoring teams, health facility management meetings, and routine review meetings. Use routine RI reports, caregiver exit interviews, and community scorecards to review gender-responsive indicators, identify emerging challenges and unintended consequences, and inform timely adaptations.

### Limitations

This program case study documents the implementation and learning from a gender-responsive immunization intervention in one primary health care unit and should therefore be interpreted within its local pastoralist context. Findings draw substantially from caregiver and implementation perspectives and may be subject to social desirability bias, particularly when discussing gender roles, caregiving practices, and household relationships. Changes in caregiving and household relationships were assessed qualitatively rather than using validated quantitative measures, and household decision-making authority was explored through participants’ accounts rather than measured directly. The findings are therefore best understood as implementation learning and emerging evidence on how gender-responsive approaches may shape caregiving and vaccination-related practices, rather than as estimates of causal effects. The relatively short implementation period also limits assessment of the sustainability of observed changes over a longer period and the ability to determine what is required for the approach to be replicated and scaled in other settings. As the intervention was implemented through existing local structures and adapted in response to community experience, was closely shaped by the local context. These considerations should be taken into account when interpreting the findings and considering their relevance to other settings.

## Conclusion

This program case study demonstrates how a gender-intentional LxD approach can reveal dimensions of zero-dose status that may remain hidden when vaccination barriers are viewed primarily as problems of knowledge, demand, or service access. Applying a gender lens to root cause analysis therefore helped uncover the underlying social and relational mechanisms through which previously documented drivers of ZD are experienced. More broadly, this suggests that gender in ZD programming is not simply about identifying whether women or men face particular barriers, but also about understanding how gendered roles, relationships, expectations, and power influence the pathways through which children become and remain unvaccinated. These insights point to the value of integrating a gender lens throughout problem diagnosis, program implementation, and continuous learning, rather than treating gender as a separate intervention domain. Doing so allows programs to adapt not only to barriers identified at the outset, but also to how interventions are experienced and how gender dynamics can evolve during implementation. Continuous learning enabled the intervention to respond to emerging challenges and to identify and address an unintended consequence as gender norms were challenged. Together, these experiences suggest that gender-responsive ZD programming is best understood as an iterative process of diagnosis, adaptation, and learning that remains responsive to the social and relational context in which vaccination decisions and behaviours occur.

## Ethical Considerations

Permission for this study was granted by the Federal Ministry of Health of Ethiopia at national, regional, and local levels for intervention and data collection activities. Ethical review for the study was granted by the Ethiopian Public Health Association (EPHA)’s institutional review board (protocol reference number EPHA/00/333/24). Informed consent for focus group discussions, key informant interviews, and costing surveys was collected by signature for all participants included in the study results.

## Authors Contributions

DD: Conceptualization, Formal Analysis, investigation, Methodology, Project administration, supervision, validation, visualization, Writing – original draft, Writing – review & editing; FAW: Conceptualization, Formal Analysis, investigation, Methodology, Project administration, supervision, validation, visualization, Writing – original draft, Writing – review & editing; AA: Conceptualization, Formal Analysis, investigation, Methodology, Project administration, supervision, validation, visualization, Writing – original draft, Writing – review & editing; HB: Conceptualization, funding acquisition, Investigation, Methodology, Project administration, Supervision, Writing – review & editing; TM: Conceptualization, funding acquisition, Investigation, Methodology, Project administration, Supervision, Writing – review & editing; NT: Conceptualization, Formal Analysis, investigation, Methodology, Project administration, supervision, validation, visualization, Writing – original draft, Writing – review & editing; RB: Conceptualization, funding acquisition, Investigation, Methodology, Project administration, Supervision, Writing – review & editing; KB: Conceptualization, Investigation, Methodology, Project administration, Supervision, Writing – review & editing; TA: Conceptualization, Investigation, Methodology, Project administration, Supervision, Writing – review & editing; JCG: Conceptualization, methodology, Writing – review & editing; JH: Conceptualization, methodology, Writing – review & editing; AG: Conceptualization, Supervision, Writing – review & editing; AO: Conceptualization, Supervision, Writing – review & editing; MH: Conceptualization, Supervision, Writing – review & editing; MA: Conceptualization, Supervision, Writing – review & editing; YL: Conceptualization, Supervision, Writing – review & editing; MK: Conceptualization, Supervision, Writing – review & editing; TO: Conceptualization, Supervision, Writing – review & editing; JS: Conceptualization, Methodology, Formal Analysis, Writing – review & editing; NF: Conceptualization, Methodology, Formal Analysis, Writing – review & editing; YT: Conceptualization, Formal Analysis, investigation, Methodology, Project administration, supervision, validation, visualization, Writing – original draft, Writing – review & editing;

## Declaration of AI Use

The authors declare that no artificial intelligence (AI) tools were used in the analysis of data, interpretation of findings, or the development of the scientific content, conclusions, or recommendations presented in this manuscript. Claude AI tools were used solely for language refinement and editorial improvement across sections of the paper. The authors take full responsibility for the accuracy, integrity, and content of the manuscript.

## Data Availability

All data produced in the present study are available upon reasonable request to the authors

## Acknowledgments

The authors would like to thank the Gates Foundation for the financial and technical support that enabled this work to be designed and implemented. We also express our sincere gratitude to health authorities at, the Federal Ministry of Health, Afar Regional state Health Bureau, Haruka Woreda, and Andido PHCU for their for their leadership, guidance, coordination, and ongoing involvement throughout the learn-by-doing (LxD) implementation under the Zero-Dose Learning Agenda. Their willingness to test new approaches, embed efforts within existing structures, and take part in ongoing learning forums played a vital role in driving this work forward. We are especially thankful to community members including zero-dose caregivers, community representatives, religious leaders and local stakeholders whose perspectives, lived experiences, and active engagement shaped every phase of the process. As, they played a central role in identifying challenges, co-developing solutions, and supporting continuous learning. The authors also appreciate the strategic and technical contributions of many individuals across the Zero-Dose Learning Agenda, including, but not limited to, Liya Wondewossen, Tove Rayman, Nahad Sadr-Azodi, Frank DelPizzo, Jessica Shearer, and Chris Wolff, as well as Natasha Brownlee and Elizabeth Katz from the Global Center for Gender Equality.

