## Supplementary Appendix for "Addressing Gendered Barriers to Immunization Uptake among Zero-Dose Children in Haruka Woreda, Afar Region, Ethiopia"



| **Table of contents** | **Page** |
| --- | --- |
| Phase 1: Diagnostic Phase: Understanding Drivers of ZD in Pastoralist Context | 2 |
| Phase 2: HCD Co-creation Phase: Designing a Gender-Responsive Intervention | 11 |
| Phase 3: Implementation and Continuous Learning | 20 |
| References | 22 |

### Phase 1: Diagnostic Phase: Understanding Drivers of ZD in Pastoralist Context

#### Quantitative Data Collection

Quantitative data were collected through a household survey among 258 randomly selected caregivers of children aged 12–23 months in Haruka Woreda. The sample size was determined using the 2018 World Health Organization (WHO) vaccination coverage cluster surveys sampling manual[1]. Eligible households/caregivers were selected using systematic random sampling. The sampling frame was established using household records and/or community-based listings to identify households with children aged 12–23 months residing in the study area. The sampling process involved identifying eligible households, determining the sampling interval based on the number of eligible households and the required sample size, and selecting a random starting point from which subsequent households were systematically selected Eligible caregivers were approached at their households, informed about the purpose and procedures of the study. Verbal informed consent was obtained from caregivers before administering the questionnaire.

Data were collected using a structured questionnaire in SurveyCTO. The questionnaire captured information on caregivers' sociodemographic characteristics, children's vaccination status, maternal and child health service utilization, household decision-making dynamics, immunization-related knowledge and perceptions, and financial, geographical, and social barriers to accessing vaccination services. The questionnaire was administered through face-to-face interviews by trained data collectors using the locally appropriate language to facilitate participants' understanding and accurate reporting. Data collectors received training on the study objectives, questionnaire administration, ethical considerations, and the use of SurveyCTO before commencing fieldwork. The questionnaire was pretested before the main data collection to assess its clarity, relevance, and appropriateness, and necessary adjustments were made based on the pretest findings. Data quality was ensured through regular supervision, review of completed interviews, and checks for completeness, consistency, and accuracy of submitted data using SurveyCTO.

As shown in Supplementary Table 1, survey findings revealed that almost all the respondents were female (98%) and housewives (88%) with very low education level (88% cannot read and write). The average age of the respondents was 28 years (range 18-45) with an average marriage age of 17 (range 12-30) while the average age to give their first birth was 19 (range 13-32) indicating early marriage and childbearing.

Among surveyed families with a 12-23 month-child without Penta1 (n=53 out of 258; 21% zero-dose [ZD] prevalence), several gendered barriers to vaccination emerged. First, ZD mothers showed fairly low health system contact, with 28% reporting any antenatal care, 9% delivering in a facility, and 8% receiving postnatal care. When expressly focusing on household and gender dynamics 36% of ZD mothers reported independently deciding to vaccinate their children, while nearly half (47%) indicated that covering vaccination-related costs was very difficult. Only 13% of ZD caregivers had received information about post-vaccination side effects, and 59% had intention to fully vaccinate their children according to the national vaccination schedule. Taken together, these findings point to interacting service-use, access, and household-level factors for ZD families.

Compared with families with under-immunized (UI) or fully immunized children in Haruka (Supplementary Table 2), ZD families also experienced a less supportive information environment, characterized by lower levels of family discussion about immunization, reduced awareness of adverse-events following immunization (AEFI), and lower intention to vaccinate their children. In addition, reported barriers to vaccination were higher for ZD families: for instance, ZD caregivers more difficulties accessing vaccination services (60% of ZD caregivers said vaccination is not at all easy to access *versus* 20-25% of fully vaccinated and UI caregivers), as well as paying vaccination-related costs (47% of ZD caregivers said it was not at all easy to pay for vaccination *versus* 12-19% of fully vaccinated and UI caregivers).

**Supplementary Table 1. Characterization of ZD families in Haruka woreda (n=53)**

| Variables | | Number of respondents | Percentage of respondents |
| --- | --- | --- | --- |
| Sex of the respondent | Male | 3 | 6% |
| | Female | 50 | 94% |
| Education of the respondent | Cannot read and write | 50 | 94% |
| | Can only read and write | 1 | 2% |
| | Primary education | 2 | 4% |
| Occupation of the respondent | Housewife | 44 | 83% |
| | Daily laborer | 1 | 2% |
| | Other private | 1 | 25 |
| | Pastoral | 7 | 13% |
| Marital status | Married/living together | 50 | 94% |
| | Divorced | 1 | 2% |
| | Widowed | 2 | 4% |
| Education of Spouse | Cannot read and write | 45 | 85% |
| | Can only read and write | 1 | 2% |
| | Primary education | 2 | 4% |
| | Secondary education | 1 | 2% |
| | Other | 1 | 2% |
| | Missing | 3 | 6% |
| Occupation of the spouse | Housewife | 3 | 6% |
| | Merchant | 4 | 8% |
| | Government worker | 2 | 4% |
| | Daily labourer | 5 | 9% |
| | Pastoral | 35 | 66% |
| | Other | 1 | 2% |
| | Missing | 3 | 6% |
| Maternal health services | ANC utilization rate | 15 | 28% |
| | Institutional delivery | 5 | 9% |
| | Home delivery | 48 | 91% |
| | Postnatal care service utilization | 4 | 8% |
| Has AEFI Information | Yes | 7 | 13% |
| | No | 23 | 43% |

| Variables | | Number of respondents | Percentage of respondents |
| --- | --- | --- | --- |
| | Not vaccinated | 23 | 43% |
| Vaccination Intention of the respondent as per the schedule | None | 17 | 32% |
| | Some | 5 | 9% |
| | All | 31 | 59% |
| Vaccination easy to pay | Not at all easy | 25 | 47% |
| | A little easy | 2 | 4% |
| | Moderately easy | 5 | 4% |
| | Very easy | 21 | 40% |
| Decision to vaccinate the child is beyond the respondent's control | Strongly disagree | 10 | 19% |
| | Disagree | 23 | 43% |
| | Neutral | 8 | 15% |
| | Agree | 11 | 21% |
| | Strongly agree | 1 | 2% |
| Vaccination easy access | Not at all easy | 32 | 60% |
| | A little easy | 3 | 6% |
| | Moderately easy | 4 | 8% |
| | Very easy | 14 | 26% |
| The respondent can get the child vaccinated upon her/his decision | Strongly disagree | 1 | 2% |
| | Disagree | 8 | 15% |
| | Neutral | 6 | 11% |
| | Agree | 29 | 55% |
| | Strongly agree | 9 | 17% |
| Decision for child vaccination | The respondent | 19 | 36% |
| | Husband/partner | 14 | 26% |
| | Jointly with spouse | 18 | 34% |
| | Another person | 2 | 4% |
| Decision for own healthcare | The respondent | 19 | 36% |
| | Husband/partner | 18 | 34% |
| | Jointly with spouse | 16 | 30% |
| Child vaccination permission needed | Yes | 10 | 19% |
| | No | 38 | 72% |
| | I am not sure | 5 | 9% |
| Permission to the mother to go to health facility for the Child’s health | Can not go alone | 2 | 4% |
| | Need permission | 19 | 36% |
| | Just inform someone | 8 | 15% |
| | Do not need permission or to inform anyone | 24 | 45% |

**Supplementary Table 2.** Maternal health service utilization, information and family environment, vaccination intention, perceived behavioural control, and decision-making autonomy by childhood vaccination status (N =258)

| Characteristic | Fully vaccinated (n = 124) | Not fully vaccinated (n = 59) | Zero dose (n = 53) | $\chi^2$ (df) | p-value | Exact p[a] |
| --- | --- | --- | --- | --- | --- | --- |
| ***Maternal health service utilization*** | | | | | | |
| **ANC utilization**[c] | | | | **37.392 (4)** | $\mathbf{1.50 \times 10^{-7}}$ | **< 0.00001** |
| Yes | 90 (72.6) | 42 (71.2) | 15 (28.3) | | | |
| No | 34 (27.4) | 16 (27.1) | 38 (71.7) | | | |
| I am not sure | 0 (0.0) | 1 (1.7) | 0 (0.0) | | | |
| **Place of delivery**[c] | | | | **18.698 (6)** | **0.0047** | **0.00424** |
| At home | 76 (61.3) | 40 (67.8) | 48 (90.6) | | | |
| At health post | 10 (8.1) | 1 (1.7) | 0 (0.0) | | | |
| At health center | 24 (19.4) | 12 (20.3) | 4 (7.5) | | | |
| Hospital | 14 (11.3) | 6 (10.2) | 1 (1.9) | | | |
| **PNC utilization** | | | | **16.214 (2)** | **0.000301** | **0.00026** |
| Yes | 42 (33.9) | 10 (16.9) | 4 (7.5) | | | |
| No | 82 (66.1) | 49 (83.1) | 49 (92.5) | | | |
| ***Information and family environment*** | | | | | | |
| **Received information on AEFI**[bc] | | | | **30.676 (4)** | $\mathbf{3.56 \times 10^{-6}}$ | **< 0.00001** |
| Yes | 93 (75.0) | 40 (67.8) | 7 (13.2) | | | |
| No | 30 (24.2) | 18 (30.5) | 23 (43.4) | | | |
| I am not sure | 1 (0.8) | 1 (1.7) | 0 (0.0) | | | |
| Not vaccinated | 0 (0.0) | 0 (0.0) | 23 (43.4) | | | |
| **Free family discussion on vaccination**[c] | | | | **16.495 (4)** | **0.0024** | **0.00217** |
| Yes | 32 (25.8) | 17 (28.8) | 2 (3.8) | | | |
| No | 86 (69.4) | 41 (69.5) | 45 (84.9) | | | |
| I do not know | 6 (4.8) | 1 (1.7) | 6 (11.3) | | | |
| **Family attitude towards vaccination**[c] | | | | **28.257 (4)** | $\mathbf{1.11 \times 10^{-5}}$ | **0.00003** |
| Yes | 96 (77.4) | 42 (71.2) | 25 (47.2) | | | |
| No | 3 (2.4) | 0 (0.0) | 9 (17.0) | | | |
| I am not sure | 25 (20.2) | 17 (28.8) | 19 (35.8) | | | |
| ***Vaccination intention and perceived behavioural control*** | | | | | | |
| **Vaccination intention**[c] | | | | **73.711 (4)** | $\mathbf{3.73 \times 10^{-15}}$ | **< 0.00001** |
| None | 0 (0.0) | 1 (1.7) | 17 (32.1) | | | |
| Some | 5 (4.0) | 13 (22.0) | 5 (9.4) | | | |
| All | 119 (96.0) | 45 (76.3) | 31 (58.5) | | | |

| Characteristic | Fully vaccinated (n = 124) | Not fully vaccinated (n = 59) | Zero dose (n = 53) | $\chi^2$ (df) | p-value | Exact p[a] |
|---|---|---|---|---|---|---|
| **Intention to vaccinate the child** | | | | **51.555 (6)** | $\mathbf{2.29 \times 10^{-9}}$ | **< 0.00001** |
| Disagree | 2 (1.6) | 3 (5.1) | 18 (34.0) | | | |
| Neutral | 8 (6.5) | 1 (1.7) | 5 (9.4) | | | |
| Agree | 88 (71.0) | 40 (67.8) | 21 (39.6) | | | |
| Strongly agree | 26 (21.0) | 15 (25.4) | 9 (17.0) | | | |
| **Vaccination is easy to access** | | | | **31.892 (6)** | $\mathbf{1.71 \times 10^{-5}}$ | **< 0.00001** |
| Not at all easy | 25 (20.2) | 15 (25.4) | 32 (60.4) | | | |
| A little easy | 10 (8.1) | 5 (8.5) | 3 (5.7) | | | |
| Moderately easy | 15 (12.1) | 11 (18.6) | 4 (7.5) | | | |
| Very easy | 74 (59.7) | 28 (47.5) | 14 (26.4) | | | |
| **Vaccination is easy to pay for** | | | | **28.266 (6)** | $\mathbf{8.37 \times 10^{-5}}$ | **0.00007** |
| Not at all easy | 15 (12.1) | 11 (18.6) | 25 (47.2) | | | |
| A little easy | 7 (5.6) | 5 (8.5) | 2 (3.8) | | | |
| Moderately easy | 18 (14.5) | 7 (11.9) | 5 (9.4) | | | |
| Very easy | 84 (67.7) | 36 (61.0) | 21 (39.6) | | | |
| **Decision is beyond my control**[c] | | | | **14.708 (8)** | **0.065** | **0.06025** |
| Strongly disagree | 34 (27.4) | 16 (27.1) | 10 (18.9) | | | |
| Disagree | 63 (50.8) | 30 (50.8) | 23 (43.4) | | | |
| Neutral | 2 (1.6) | 5 (8.5) | 8 (15.1) | | | |
| Agree | 23 (18.5) | 8 (13.6) | 11 (20.8) | | | |
| Strongly agree | 2 (1.6) | 0 (0.0) | 1 (1.9) | | | |
| ***Decision-making autonomy and permission*** | | | | | | |
| **Who decides on child's vaccination**[c] | | | | **11.436 (6)** | **0.076** | **0.07305** |
| Respondent (myself) | 52 (41.9) | 24 (40.7) | 19 (35.8) | | | |
| Husband/partner | 13 (10.5) | 10 (16.9) | 14 (26.4) | | | |
| Jointly with spouse | 58 (46.8) | 25 (42.4) | 18 (34.0) | | | |
| Another person | 1 (0.8) | 0 (0.0) | 2 (3.8) | | | |
| **Who decides on your own healthcare**[c] | | | | **8.714 (6)** | **0.190** | **0.18706** |
| Respondent (myself) | 49 (39.5) | 27 (45.8) | 19 (35.8) | | | |
| Husband/partner | 22 (17.7) | 14 (23.7) | 18 (34.0) | | | |
| Jointly with spouse | 51 (41.1) | 18 (30.5) | 16 (30.2) | | | |
| Another person | 2 (1.6) | 0 (0.0) | 0 (0.0) | | | |

**Notes**

Values are n (%). Percentages are column percentages calculated within each vaccination-status group. p-values are from the Pearson chi-square test of independence comparing the three groups simultaneously; no continuity correction was applied.

[a] Exact p is a Monte Carlo exact p-value for the r × c table conditional on the observed margins (100,000 replicates), reported for every variable so that results are comparable across rows. Values below the resolution of the simulation are shown as < 0.00001.

[b] The "Not vaccinated" response category is structurally restricted to the zero-dose group, so it was excluded from the test of association (zero-dose $n = 30$ for this test). Retaining all four categories yields $\chi^2 = 109.774$, $df = 6$, $p = 2.27 \times 10^{-21}$, which largely reflects the study design rather than a substantive association.

[c] More than 20% of expected cell counts were below 5, or the minimum expected count was below 1, so the asymptotic chi-square approximation is unreliable; the Monte Carlo exact p-value should be preferred for these variables (ANC utilization; Place of delivery; Received information on AEFI; Free family discussion on vaccination; Family attitude towards vaccination; Vaccination intention; Decision is beyond my control; Who decides on child's vaccination; Who decides on your own healthcare).

Abbreviations: ANC, antenatal care; PNC, postnatal care; AEFI, adverse events following immunization.

#### Qualitative Data Collection

Qualitative data were collected from purposively selected participants representing different groups across the routine immunization (RI) system. These included zero-dose (ZD) mothers and fathers, healthcare workers, health managers, immunization partners, and community representatives, including religious leaders, community leaders, community volunteers, traditional birth attendants, and representatives from the Women's Affairs office. (Supplementary Table 3). Participants were purposively selected based on their experiences, knowledge, roles, and involvement in childhood immunization.

Data collection methods comprised focus group discussions (FGDs), in-depth interviews (IDIs), key informant interviews (KIIs), and journey mapping exercises (Supplementary Table 3). These complementary methods were used to capture perspectives and experiences at individual, household, community, and health system levels. FGDs explored shared experiences, community perceptions, social norms, and collective views regarding childhood immunization/ drivers of zero-dose status. IDIs provided an opportunity to explore individual experiences, beliefs, and challenges associated with the drivers of zero-dose status. KIIs were conducted with health system actors and other relevant stakeholders on immunization service delivery and the contextual factors influencing vaccination access and utilization. Journey mapping exercises explored caregivers' experiences along the pathway to accessing immunization services, helping to identify barriers and enabling factors encountered at different stages of the vaccination journey.

Participants were identified and approached through health facilities, with support from local community structures. Recruitment considered eligibility and their willingness to participate. Data collection was conducted by trained facilitators and interviewers using semi-structured discussion guides tailored to the different participant groups and data collection methods. discussion guides and informed consent forms were translated into Afar language to facilitate participants' understanding of the study procedures, objectives and questions. Written informed consent was obtained from participants before data collection.

Discussions and interviews were conducted in 2 languages (Amharic and Afar), with translation support where necessary, to facilitate participants' understanding and expression of their experiences. Data were documented through audio-recordings and field notes.

**Supplementary Table 3. Qualitative data collection by user group and method, Haruka Woreda**

| Participants | Method | Number of individuals or sessions |
| --- | --- | --- |
| Zero-dose Mothers | FGD | 4 |
| Zero-dose Fathers | FGD | 4 |
| Zero-dose Caregivers | IDI | 4 |
| | Journey mapping | 2 (1 with ZD mothers, 1 with ZD fathers) |
| Health care workers | FGD | 1 |
| | KII | 3 |
| Health managers | KII | 4 |
| Immunization partners | KII | 3 |
| Religious leaders | FGD | 1 |
| Community leaders | FGD | 1 |

| | | |
|---|---|---|
| Community volunteers | FGD | 1 |
| Women's Affairs office | KII | 1 |
| Traditional birth attendants | KII | 2 |

Qualitative data were thematized using the Exemplars in Global Health (EGH) Vaccine Delivery Framework[2–4], which organizes vaccination barriers across four domains: Intent, Access, Readiness, and Service Delivery:

- **Intent**: How awareness and knowledge, attitudes and perceptions, norms, and agency contribute to caregiver decision-making and ultimately their intentions to vaccinate.
- **Access**: The physical, financial, and logistical ability of caregivers to reach vaccination services, including distance, cost, and time constraints.
- **Readiness:** Capacity of the health system to deliver services, including availability of trained staff, supplies, infrastructure, and community outreach mechanisms.
- **Service delivery**: How services are provided, including the quality of interactions, timeliness, responsiveness, and overall care experience.

Qualitative data were downloaded and systematically analysed using the Miro Board, a collaborative online whiteboard platform that served as the primary analytical workspace, enabling the team to cluster similar responses, identify and organize recurring themes, and generate Insight across the four domains. To identify and analyse the drivers and root causes of zero-dose status, we engaged five user groups (Box 3 in the main manuscript)**,** representing key perspectives within the RI system. The groups were identified from the diagnostic findings based on shared experiences, roles, barriers, and influence on vaccination access and decision-making. Their perspectives informed the prioritization of drivers and subsequent co-design process.

The diagnostic revealed multiple interrelated barriers spanning the four EGH framework domains, making it more difficult for caregivers to access and use RI services consistently and contributing to ZD status. Most prioritized drivers were also reported consistently across user groups, strengthening confidence in their relevance. For example, concerns about vaccination side effects were independently raised by ZD mothers and fathers, health care workers, and religious leaders. Based on the overall diagnostic, we also synthesised insights into four categories (Supplementary Table 4) 1) **confirmatory** or aligned with existing evidence about ZD for Haruka; 2) **deepening or** adding further clarity about a known barrier; 3) **reframing,** or changing how a known barrier was understood; and 4) **novel,** or identifying a driver or cause of ZD that was not previously recognized in Haruka.

**Supplementary Table 4.** Synthesized ZD driver insights, by thematic category

| Driver category | Synthesized driver findings in Haruka, Afar, Ethiopia |
| --- | --- |
| Confirmatory | Distance to services and cost of transportation<br>Limited caregiver knowledge of vaccination schedules<br>Inadequate counselling at the point of vaccination<br>Weak microplanning practice<br>Limited community engagement in RI activities<br>Interruptions in service delivery. |
| Deepening | Caregivers who described divine protection as sufficient to keep children well were found to be expressing a household perception rather than religious doctrine: religious leaders confirmed that no religious teaching opposes vaccination. The barrier was therefore not a matter of faith requiring theological engagement, but of household belief that trusted leaders were positioned to address. |
| Reframing | Pastoralist mobility emerged not simply as a characteristic of the community but as a health-system coordination problem. Limited mechanisms existed to track population movement or maintain children's immunization status across relocation, shifting the locus of the barrier from community behaviour to system capability. |
| Novel | Fear of post-vaccination side effects, initially understood as a knowledge or risk-perception issue, proved to be bound to gendered caregiving responsibilities and household decision-making: mothers managed reactions alone and were blamed for them, while fathers held decision-making authority without information |

### Phase 2: HCD Co-creation Phase: Designing a Gender-Responsive Intervention

**Supplementary Table 5**. Prioritized drivers of zero-dose status, underlying root causes, and solutions identified through participatory co-creation

| User group | Prioritized driver | Underlying root cause | Prioritized solution |
| --- | --- | --- | --- |
| Zero-dose mothers | Fear of post-vaccination side effects and the household consequences that follow | No platform exists where mothers can learn to recognize and manage common side effects, or share experiences with other caregivers who have faced the same situation | Mother-to-mother support groups |
| | Cost of reaching vaccination services, including transport cost and time lost from livelihood activities | Outreach sessions are irregular, so caregivers must travel to distant fixed facilities at their own expense | Consistent outreach vaccination service delivery |
| Zero-dose fathers | Limited knowledge of the vaccination schedule and the benefits of vaccination | Immunization information is not delivered to fathers, leaving them without a channel through which to learn about vaccination | Information sharing through father-to-father meetings |
| | Lack of means of transportation to access vaccination sites | Outreach vaccination services are not established in or near the settlements where pastoralist families live | Establishment of temporary vaccination sites |
| Health care workers | Inadequate counselling by vaccinators on what side effects to expect and how to manage them at home | Vaccinators lack a communication material to structure side-effect education during a session | Counselling job aid materials to support vaccinators during health education |
| | Perception of pastoralist mobility as a barrier to vaccination | Absence of a system between facilities to trace and follow up on children's immunization status and vaccinate when a family relocates | **Immunization Link:** a formal system within the primary health care unit and community structures to track community movement and provide immunization services |
| EPI managers | Outreach vaccination is inadequately planned and under-resourced | Population movement is not captured adequately in routine data, so Health care workers cannot prepare plans to adequately allocate resources for outreach | Linkage between the primary health care unit, health posts, and community leaders |

| User group | Prioritized driver | Underlying root cause | Prioritized solution |
|---|---|---|---|
| | Weak microplanning and limited community involvement | No formal coordination platform links kebele, health facility, and woreda levels to share and act on information about pastoralist population movement | A collaboration for mapping pastoralist community movement patterns |
| Community representatives | Community representatives are unable to respond when caregivers raise concerns about vaccination | Representatives have not been equipped with accurate information on side effects and their management, to educate caregivers | Community representatives co-facilitating community conferences with Health Extension Workers |
| | Community members are unaware of when and where vaccination services are available | Limited collaboration and routine feedback system between community representatives and health care workers about vaccination activities | Establishing coordination platforms |
| Religious leaders | Religious leaders are not involved in routine immunization activities, despite being trusted by the community | No mechanism exists through which religious institutions can be engaged in routine immunization | Strengthening and establishing networking between religious leaders and health workers |
| | Religious leaders cannot speak accurately about vaccination when community members ask them | There is limited access for religious leaders to increase their immunization knowledge | Capacity building on immunization for religious leaders |

### Supplementary Figure 1. Prototyping of intervention concepts: from lean concept sheets through stakeholder validation to high-fidelity intervention design

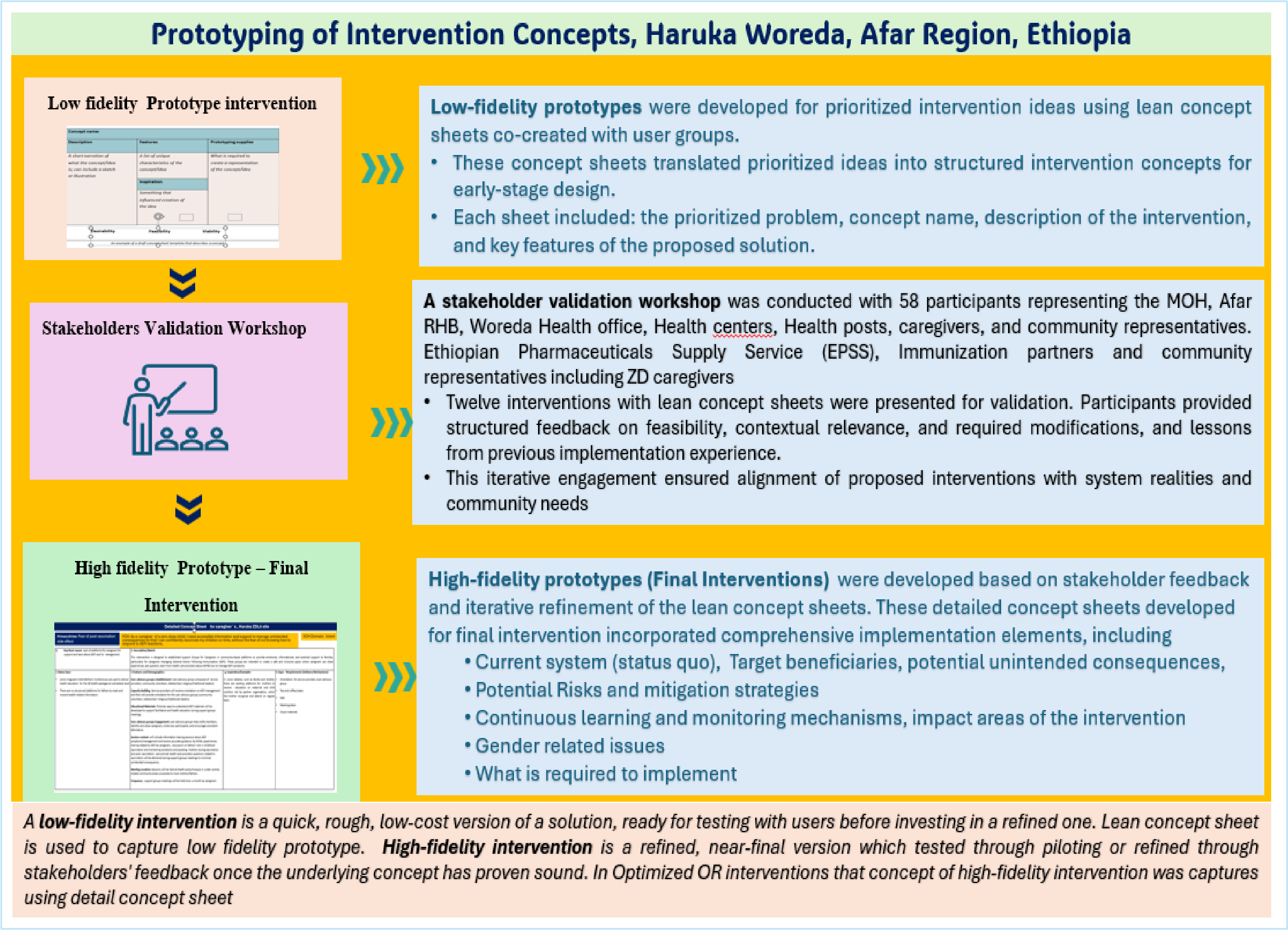

#### Supplementary Box 1: User Advisory Group (UAG)

The User Advisory Group (UAG) is a joint community- and health system–based advisory group established following the co-creation process to bring together influential voices from across the caregiver, community, and health-system levels. It comprised female and male caregivers, Health Extension Workers (HEWs), health care providers, community volunteers, religious leaders, and kebele leaders.

UAG members were trusted individuals who had participated in the Human-Centred Design (HCD) process, as well as influential people from the implementation kebeles, and they represented the perspectives and experiences of their respective user groups. The UAG provided a platform for bringing these different perspectives together and continued to convene throughout implementation to support continuous learning, adaptation of the intervention, and community ownership.

Roles of UAG members in implementation:

- Identifying zero-dose children — through household visits, routine community interactions, existing social networks, and referrals from community members and health facilities.
- Engaging caregivers — approaching mothers and fathers, explaining the intervention, discussing participation with both spouses, and scheduling sessions at times and locations convenient for families.
- Facilitating support groups — co-facilitating separate discussions for mothers and fathers using the pictorial job aid, encouraging dialogue and respectful participation.
- Linking children to vaccination — referring eligible zero-dose children to routine immunization through primary health care unit static and outreach sessions.
- Following up — conducting household follow-up for caregivers who missed sessions or vaccination appointments and reinforcing key messages.
- Supporting continuous learning — participating in reflection meetings to review implementation experience, identify challenges, and recommend adaptations

### Supplementary Table 6. Design of the continuous learning platform for the Community Connect for AEFI Response intervention

| Continuous learning mechanism | Frequency | Participants | purpose |
| --- | --- | --- | --- |
| User Advisory Group (UAG) meetings | Monthly | UAG members: caregivers, health care workers, Health Extension Workers, community volunteers, community leaders, and religious leaders (Box 5). | Designed as the intervention's regular Continuous learning platform. The purpose is to review what is and is not working, identify action points, and agree adaptations for the following round — placing the authority to change delivery with the community actors who deliver it. |
| Caregivers focus group discussions | At the end of each support group discussion series | Mothers and fathers who have completed the support group discussions. | Designed to capture caregiver experience in greater depth than session feedback allows, including perceived benefits and changes in vaccination knowledge and household decision-making. The purpose is to provide qualitative insight into whether the intervention is reaching the prioritized drivers and root causes, and to surface unintended consequences that operational monitoring would not detect. |
| After-Action Review and field visit | Evey six month | Participants spanning national, regional, zonal, woreda, facility, partner, and community levels, including UAG members, caregivers of previously zero-dose children, religious leaders, and kebele leaders. | Designed as a multi-level reflection point on progress, challenges, and adaptations across community and service-delivery levels, with an accompanying field visit enabling stakeholders to observe delivery directly and engage with caregivers, UAG members, and health workers. |

### Theory of Change

A theory of change (TOC) mapped how the intervention's core components parallel support groups for mothers and fathers, supported by community-based identification and linkage of ZD families to vaccination services—were expected to improve caregivers’ knowledge and engagement, strengthen shared responsibility for vaccination and post-vaccination care, and reduce household conflict related to vaccination side effects, ultimately contributing to reduced ZD (Supplementary Figure 2).

The TOC also incorporated key assumptions such as caregivers’ ability and willingness to participate and community actors’ capacity to sustain engagement with these assumptions monitored alongside outcome indicators. These assumptions were also tracked alongside outcome indicators. To monitor progress, a monitoring, evaluation, and learning (MEL) plan was developed comprising indicators disaggregated by sex, kebele, and support group, drawing on facility registers, FGD and UAG meeting minutes (Supplementary Table 7). Consistent with the intervention's gender-responsive design, most indicators were tracked separately for female and male caregivers to assess whether the two arms of the theory of change were progressing accordingly.

#### Supplementary Figure 2. Theory of Change (TOC) for Community Connect for vaccination side effect response intervention in Haruka

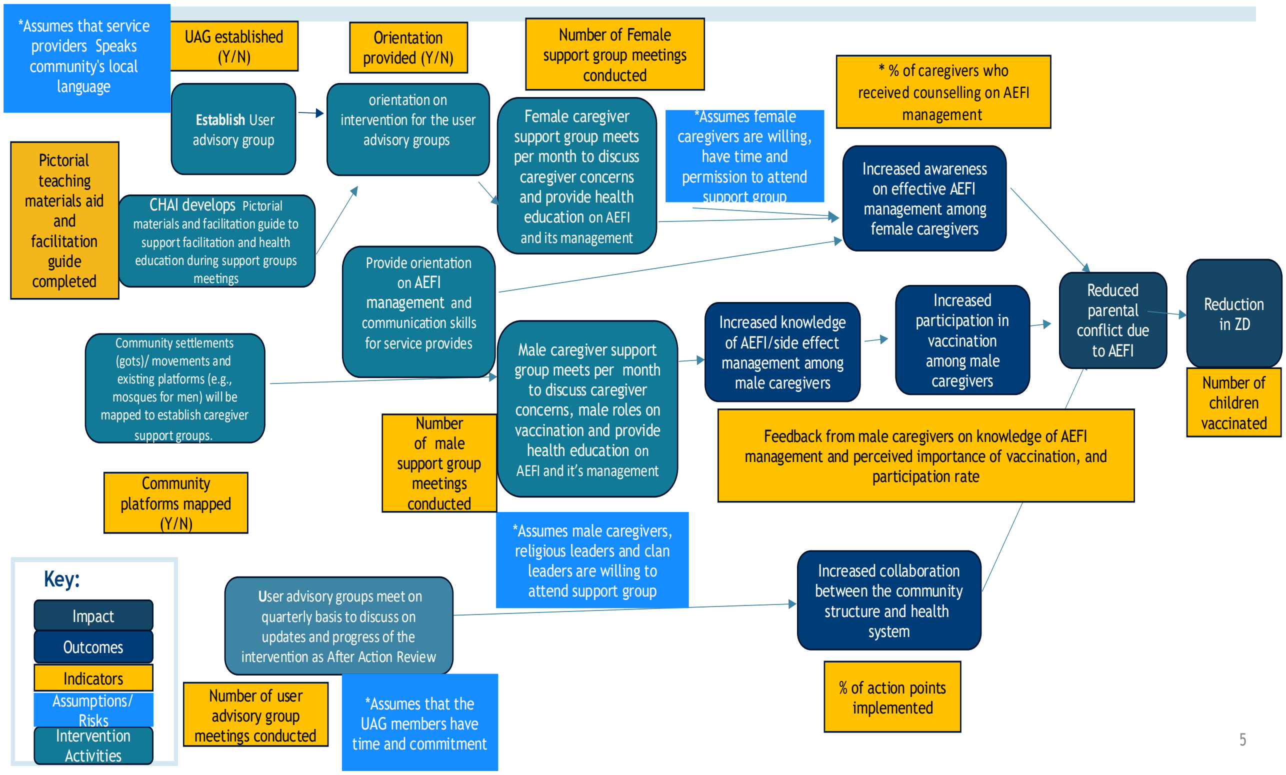


#### Supplementary Table 7. Monitoring, Evaluation and Learning (MEL) Plan for Community Connect for AEFI Response, Haruka woreda

| Indicator | Indicator Definition | Disaggregation | Data source | Frequency of data collection |
| --- | --- | --- | --- | --- |
| Pictorial teaching materials aid and facilitation guide completed (pictorial teaching aid development in local language) | N/A | N/A | Training summary report | Once |
| UAG established (Y/N) | N/A | N/A | Report | Once |
| Orientation provided to UAG (Y/N) | N/A | Kebele, support groups | Report | Once |
| Community platforms mapping done (Y/N) | N/A | N/A | Meeting minutes | Once |
| Number of community support group meetings conducted | Total number of participants in community support group meetings | Support Group (male and female caregivers) | Meeting minutes (bi-weekly), compiled into monthly summary | Bi-weekly |

| Indicator | Indicator Definition | Disaggregation | Data source | Frequency of data collection |
| --- | --- | --- | --- | --- |
| Number of user advisory group meetings conducted | N/A | Kebele | UAG report | Monthly |
| Feedback from female caregivers on knowledge and capacity of side effect management, male engagement, and parental conflict status | Qualitative themes | Support Group (female caregivers), kebele | FGD and Exit interview of female caregivers | Monthly |
| % of caregivers who received counselling on side effect management | Numerator: Number of care givers interviewed who received counseling on side effect management during sessions<br><br>Denominator: Total number of care givers who received vaccination services and interviewed | N/A | Exit interview | Monthly |
| Feedback from male caregivers on knowledge of side effect management and perceived importance of vaccination | Qualitative themes | Support Group (male caregivers), Kebele | FGD of male caregivers | Monthly |
| % of action points implemented | Numerator: # of action points implemented; Denominator:- Total # of action points | N/A | UAG meeting minutes | Monthly |
| Number of ZD children vaccinated | Total number of children under 5 receiving Penta 1 | Facility, sex, kebele | EPI Registers | Monthly |

### Supplementary Table 8. Implementation protocol for the Community Connect for AEFI Response intervention: delivery sequence and design rationale

| Stage | What was done | Responsible | Design rationale / practical consideration |
| --- | --- | --- | --- |
| 1. Identification of zero-dose families | ZD families identified through household visits, routine community interactions, and existing social networks | UAG members | Used existing community relationships rather , so identification did not depend on families already being in contact with the health system the reason many had been missed |
| 2. Invitation of both caregivers | Both the mother and the father of each identified household invited to participate | UAG members | Inviting only the mother would have reproduced the pattern the intervention was designed to change; the father's invitation was explicit, not implied |
| 3. Scheduling and location | Times and locations agreed jointly between families and facilitators | UAG members with participating families | Accommodated the daily responsibilities of both caregivers, particularly women's childcare and household work. Negotiated rather than imposed, since fixed scheduling had previously excluded mothers |
| 4. Session structure | Three sessions per round, delivered over three consecutive days | UAG facilitators | Consecutive-day delivery was an adaptation from an earlier weekly schedule, which proved difficult to sustain given seasonal mobility |
| 5. Parallel gender-matched delivery | Mothers and fathers attended separate, simultaneous sessions covering the same content | UAG facilitators (gender-matched) | Same information to both caregivers, but separate spaces so that household authority and caregiving burden could be discussed openly — subjects unlikely to surface in mixed-sex sessions |
| 6. Dual facilitation model | UAG members and health workers co-facilitated each session using the pretested pictorial job aid | UAG members and health centre staff | The job aid provided standardized visual content; UAG facilitators supplied local language, cultural reference, and lived experience; health workers provided technical clarification |
| 7. Guided discussion | Facilitators elicited participants' existing knowledge and practices before delivering key messages, using set discussion questions | UAG facilitators | Surfacing existing practices — including harmful home remedies — was necessary before they could be addressed; correcting practices that had not been voiced would not have worked as much |
| 8. Willingness | Caregivers asked directly about willingness to vaccinate their ZD children following the discussions | UAG facilitators | Made the transition from discussion to action explicit rather than assumed |
| 9. Linkage to services | Children of consenting caregivers linked to existing static or outreach vaccination services | UAG members and health workers | Deliberately used existing routine immunization delivery rather than creating a parallel vaccination channel, so that gains would not depend on the project continuing |
| 10. Follow-up | Vaccination status of linked children tracked and reported through the continuous learning platform | UAG and health centre EPI focal person | Closed the loop between community discussion and service uptake, and provided the data reported in the implementation outcomes section |

### Phase 3: Implementation and Continuous Learning

#### Supplementary Table 9. Overview of the Community Connect for AEFI Response intervention

| Component | Description |
| --- | --- |
| Intervention description | Support group discussions (SGDs) with zero-dose families, delivered in round, where one round has three sessions and runs parallelly for mothers and fathers. Sessions are facilitated by trained UAG) facilitators using a pictorial job aid designed for low-literacy settings. The intervention enabled both caregivers to receive similar information while maintaining separate spaces for open discussion, with the aim of strengthening shared understanding, joint decision-making, and shared responsibility for vaccination and post-vaccination care. |
| Support group discussion content | Session 1: Benefits of childhood vaccination and the RI schedule<br>Session 2: Recognition and management of common post-vaccination symptoms<br>Session 3: Male engagement, shared parental responsibility, household communication, and joint decision-making |
| Identification and enrolment | Zero-dose families are identified and linked to SGD sessions through household visits, existing community and social networks, and referral by UAG and caregivers who have already participated. |
| Target groups | Primary: Caregivers of zero-dose children,<br>Secondary: Health care workers<br>Tertiary: Community and religious leaders, to strengthen linkage between trusted community structures and the health system. |
| Geographic scope | Andido PHCU catchment, Haruka Woreda, covering six kebeles: Andido, Andada, Bury, Bonta, Hasoba, and Kelate. |
| Implementation Period | Intervention Implementation period: July 2025 to December 2025 (reporting period). |
| Intervention Delivery platform | Community-based support group discussions, linked to existing primary health care unit static and outreach vaccination services. |
| Continuous learning mechanisms | UAG meetings (weekly at start-up, then monthly), caregiver FGD and AAR with field visit. These mechanisms provided opportunities to identify emerging challenges, reflect on implementation, and adapt the intervention. |

#### Supplementary Table 10. Caregiver participation in support group discussions, by round

| Round of SGD | Location | Mothers | Fathers | Total Participants | Couples (n) | Proportion of couples | Context |
| --- | --- | --- | --- | --- | --- | --- | --- |

| | | | | | | | |
|---|---|---|---|---|---|---|---|
| Round 1 | Guest House | 16 | 17 | 33 | 7 | 43.8% | Many husbands were away due to cattle herding or work. Some mothers were divorced or widowed. |
| Round 2 | Bonta | 26 | 30 | 56 | 24 | 92.3% | |
| Round 3 | Andada / Bury | 22 | 18 | 40 | 18 | 81.8% | Some husbands were away with livestock. One husband had two wives, affecting couple matching. |
| Round 4 | Keleat /Hasoba | 20 | 13 | 33 | 13 | 65.0% | Three mothers attended alone due to widowhood & 4 husbands traveling for work. |
| Round 5 | Andido | 27 | 25 | 52 | 25 | 92.6% | |
| Overall | All Sites | 111 | 103 | 214 | 87 | 78.4% | Overall participation shows a strong shift toward couple-based engagement despite mobility and social constraints. |
